# *Estimating the hospital burden of* respiratory viruses after adjustment for partial virological testing

**DOI:** 10.64898/2026.12.22.26370830

**Authors:** George Shirreff, Aby Ba Diallo, Claire Nour Abou Chakra, Cédric Dananché, Jean-Philippe Rasigade, Philippe Vanhems, Jean-Sébastien Casalegno, Denis Monneret, Alexandre Gaymard, Antonin Bal, Vanessa Escuret, Maude Bouscambert-Duchamp, Laurence Josset, Cécile Chauvel, Marta C. Nunes

## Abstract

**Introduction:** Respiratory viruses cause significant morbidity and mortality, but estimates of virus-specific burden are often biased by non-systematic virological testing and imperfect attribution of disease to individual pathogens. We developed a framework to improve estimation of respiratory virus burden from hospital data.

**Methods:** We analysed routine clinical, laboratory and administrative data from patients with respiratory signs and symptoms visiting a multisite university hospital between 2016 and 2025. Hospital indicators including emergency department (ED) visits, hospital admissions and deaths were attributed to viruses present at admission based on PCR test. To improve ascertainment, we developed dynamic viral clearance and classification models to adjust burden estimates for delayed testing, absence of testing and deaths occurring after discharge.

**Results:** Routine testing was limited across all respiratory viruses, particularly among patients attending the ED only. Overall adjusted incidence increased by approximately 20% for influenza viruses but by 100% or higher for rhinovirus/enterovirus, adenovirus and parainfluenza virus. After adjustment, the relative contribution of SARS-CoV-2 and influenza to overall burden decreased.

**Conclusion:** Non-systematic virological testing underestimates the contribution of less frequently tested viruses. This analytical approach provides the means of generating more accurate disease burden estimates from routine hospital data, which may improve prioritisation.

## Introduction

Viral respiratory infections are a major cause of morbidity and mortality worldwide, particularly in young children, older adults and those with underlying conditions. In 2021, there were an estimated 344 million episodes of lower respiratory tract infection (LRI) and 2.2 million associated deaths globally, with influenza and respiratory syncytial virus (RSV) accounting for 10% and 3% of these deaths, respectively ^1^. Although influenza and RSV have long been recognised as major contributors to severe respiratory disease, the epidemiology of respiratory viruses has changed considerably in recent years. The emergence of severe acute respiratory syndrome coronavirus 2 (SARS-CoV-2) profoundly altered patterns of virus transmission through both direct and indirect effects, including viral circulation, population immunity, care-seeking behaviour and diagnostic practices ^2,3^. At the same time, the introduction of new preventive measures against RSV is beginning to reshape the epidemiology of RSV-associated disease ^4,5^. Beyond influenza, RSV and SARS-CoV-2, other respiratory viruses, including rhinovirus/enterovirus (RV/EV), human metapneumovirus (hMPV), parainfluenza viruses (PIV), adenovirus (ADV) and non-SARS human coronaviruses (hCoV), also contribute substantially to seasonal respiratory disease burden and healthcare utilisation ^6–9^. Although the increasing use of multiplex polymerase chain reaction (PCR) testing improved their detection, testing practices remain highly heterogeneous across viruses and settings, making direct comparisons of virus-specific disease burden challenging.

Reliable disease burden estimates are essential for surveillance, allocating healthcare resources and evaluating interventions. For influenza, RSV and SARS-CoV-2, several burden-estimation frameworks have combined surveillance data with correction factors that account for under-reporting, imperfect diagnostic sensitivity and incomplete testing ^10–15^. Other studies have estimated pathogen under-reporting rates using seasonal trends ^16,17^. While these approaches have provided important evidence, they generally rely on extensive, pathogen-specific surveillance systems that provide both comprehensive case counts as well as robust estimates of the correction factors required to account for incomplete ascertainment. Such infrastructure exists for the most intensively monitored respiratory viruses (influenza, RSV and SARS-CoV-2) but is generally unavailable for other viruses. Moreover, routine clinical testing evolves over time and is often selective, influenced by patient age, clinical severity, and healthcare setting ^18^. Consequently, case counts based solely on laboratory-confirmed infections may reflect testing practices as much as true disease burden. Viruses that are routinely screened, such as SARS-CoV-2 during the pandemic, may therefore appear to dominate hospital burden, whereas viruses included less consistently in diagnostic panels may be systematically underestimated. Severe RSV disease is generally associated with infants, but incomplete testing in older adults may miss considerable burden in the elderly ^19^.

Several less-studied viruses have nevertheless been associated with substantial healthcare use ^20^. RV/EV circulate throughout the year, are frequently detected in patients with acute respiratory infection (ARI) ^21^ and have been linked to increasing hospitalisation rates in children in some settings ^22^. hMPV has been associated with LRI in both children and older adults ^23^ ^24^. PIV, ADV and hCoV are also detected in hospitalised patients with respiratory illness and may contribute substantially to severe disease, particularly in children, older adults and immunocompromised patients ^25–27^. These findings suggest that restricting burden estimation to routinely monitored viruses may provide an incomplete picture of the causes of respiratory-virus-associated healthcare demand. To our knowledge, few approaches have addressed this challenge by estimating the burden of multiple respiratory viruses simultaneously using routinely collected hospital data while accounting for differences in testing practices.

The objective of this study was to estimate the burden associated with community-acquired respiratory virus infections. We estimated the contribution of different viruses to emergency department visits, hospital admissions, intensive care unit (ICU) admissions and deaths using a retrospective cohort from 2016 to 2025, from a university hospital in France. We developed innovative analytical methods which leverage patient-level clinical, diagnostic and laboratory data to account for incomplete ascertainment arising from delayed testing, absence of testing, and deaths occurring after discharge.

## Results

### Testing patterns and need for burden adjustment

Testing patterns at admission varied substantially across respiratory viruses, with approximately 42% of included patients being tested for influenza A, influenza B or SARS-CoV-2 (this virus since the 2019/2020 season) on days 0-2 after admission, compared with only 25% for RSV and less than 15% for the other viruses. A small proportion of patients (1-3%) were first tested for a given virus between days 3 and 6 after admission, but the majority were not tested at all (57-59% for influenza and SARS-CoV-2, 72% for RSV, and more than 80% for hMPV, RV/EV, ADV, PIV and hCoV). Rates of testing at admission improved for all viruses over the study period, with steady improvements across all ages for influenza A and influenza B resulting in the majority of admissions across all age groups being tested for influenza and SARS-CoV-2 in the most recent season (Figure 1). For RSV, the proportion tested increased from 60 to 80% in children and from 10 to 35% in adults, while for hMPV, RV/EV, ADV and PIV proportion tested increased considerably in children but more slowly in adults.

**Figure 1.**
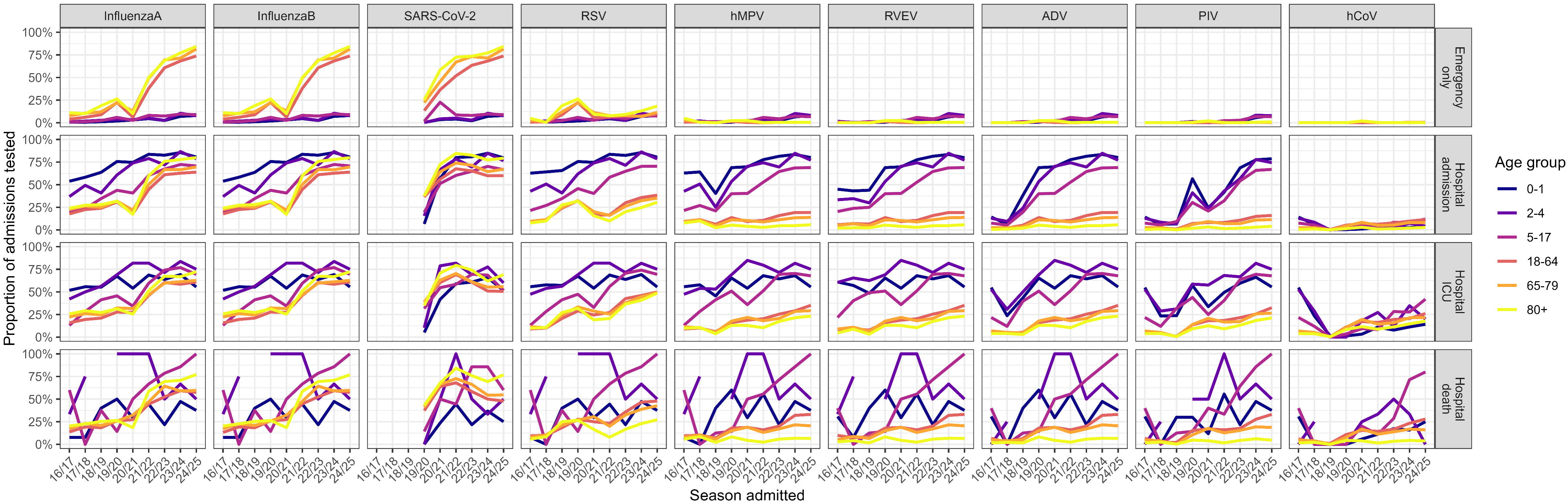
Proportion of testing on days 0-2 after admission by season, age group, virus, and outcome. Row labels indicate the outcome associated with the hospital visit, and column labels indicate the virus.

For patients who provided a positive sample for a single respiratory virus 0-2 days after arrival in hospital, they were considered a confirmed positive (Table 1), and any burden of disease was attributed to having acquired this virus within the community.

**Table 1.** Observed and inferred respiratory virus infections estimated to be present at hospital admission before and after adjustment for incomplete ascertainment. For each virus, the number of hospital admissions from community infections confirmed (tested positive on day 0-2 after admission), inferred from late testing (sum of the infection probabilities as inferred by the virus clearance model) or inferred among patients without a virological test within 6 days after admission (sum of the infection probabilities as inferred by the classification model). Total inferred infections represent the sum of the confirmed infections and the two inferred components. Adjusted totals account for patients with multiple inferred viruses. Values in parentheses indicate 95% credibility intervals.

| **Virus** | **Confirmed (positive day 0-2)** | **Inferred from late testing (tested day 3-6)** | **Inferred from untested (no test within 6 days)** | **Total inferred** | **Adjusted total** | **Ratio adjusted ÷ confirmed** |
|---|---|---|---|---|---|---|
| **Influenza A** | 3865 | 305.0<br>(242.3, 314.3) | 860.9<br>(460.1, 1376.1) | 5030.8<br>(4567.5, 5555.4) | 4954.3<br>(4536.6, 5450.2) | 1.28<br>(1.17, 1.41) |
| **Influenza B** | 904 | 96.6<br>(44.5, 106.4) | 199.1<br>(23.3, 471.7) | 1199.7<br>(971.7, 1482.1) | 1160.8<br>(965.8, 1422.3) | 1.28<br>(1.07, 1.57) |
| **SARS-CoV-2** | 3972 | 312.7<br>(226.9, 320.2) | 1152.2<br>(995.1, 1349.9) | 5436.9<br>(5194.0, 5642.1) | 5401.1<br>(5174.0, 5586.2) | 1.36<br>(1.30, 1.41) |
| **RSV** | 2984 | 183.9<br>(134.9, 190.7) | 757.7<br>(387.5, 1496.7) | 3925.6<br>(3506.5, 4671.4) | 3772.5<br>(3447.6, 4376.0) | 1.26<br>(1.16, 1.47) |
| **hMPV** | 625 | 64.3<br>(40.0, 70.3) | 229.6<br>(24.1, 947.9) | 918.9<br>(689.1, 1643.2) | 879.5<br>(681.4, 1486.3) | 1.41<br>(1.09, 2.38) |
| **RVEV** | 1934 | 281.6<br>(226.3, 290.6) | 1935.2<br>(178.7, 8161.0) | 4150.8<br>(2339.1, 10385.6) | 3807.5<br>(2278.8, 9289.6) | 1.97<br>(1.18, 4.80) |
| **ADV** | 127 | 33.7<br>(13.9, 39.5) | 236.3<br>(3.5, 1105.1) | 397.0<br>(144.4, 1271.6) | 298.3<br>(140.2, 850.6) | 2.35<br>(1.10, 6.70) |
| **PIV** | 266 | 49.5<br>(30.5, 54.4) | 419.1<br>(9.1, 1868.2) | 734.6<br>(305.7, 2188.6) | 600.5<br>(296.7, 1756.6) | 2.26<br>(1.12, 6.60) |

### Virus present at admission – adjustment for late testing

For patients who were first tested 3-6 days following arrival, latent class virus-specific clearance models were applied to their virological test results in order to distinguish community-acquired from nosocomial infections. These models required estimation of virus-specific parameters for test sensitivity at admission, viral decay, and probability of a false positive test, as well as age- and virus-specific community prevalence estimates. Parameter estimates are presented in Supplementary Table 1, with model fits shown in Supplementary Figure 1 and Supplementary Figure 2 (for details see “Model validation” in the Supplementary Information).

The resulting models were then applied to patients first tested between days 3 and 6 after admission to estimate the probability that they had been infected before admission. We identified substantial numbers of infections likely to have been present at admission (Table 1). The largest numbers of inferred infections were estimated for SARS-CoV-2 (312.7), influenza A (305.0) and RV/EV (281.6).

### Virus present at admission – adjustment for untested patients

For patients who received no test at all within 7 days of arrival, machine-learning classification models were used to predict the likelihood of their having arrived with a community-acquired infection, using the breadth of routinely available data. Virus-specific models were trained on patients with known virological test results and then applied to those without.

Models were validated by examining the discrimination between positive and negative test results, and by cross-validation analyses (for details see “Model validation” in the Supplementary Information, Supplementary Figure 3 and Supplementary Table 2). The variables which contributed most consistently to the classification included virus-specific ICD-10 diagnostic codes, epidemic season, calendar week and patient age, while laboratory markers played an important role in classification of ADV, PIV and hCoV (Supplementary Table 3). The predictive models were able to distinguish patients with known test results (Supplementary Figure 3), with the exception of hCoV, which was then excluded from adjustment analyses.

Applying these models to untested patients resulted in substantially larger adjustments than those obtained through the late-testing analysis, across all viruses (Table 1). The largest inferred increases were estimated for RV/EV (1935.2), SARS-CoV-2 (1152.2), influenza A (860.9) and RSV (757.7). After modifying the adjustment for the possibility of infection with different viruses, the proportional increases ranged from 26% for RSV to 135% for ADV (Table 1).

### Adjustment for deaths after hospital discharge

For the estimation of the mortality burden, the cohort only contained information on deaths which had occurred within hospital, thereby missing deaths occurring after discharge but nevertheless attributable to the original infection. We used national data from the Système National de Santé (SNDS) to augment our data with probabilities of death occurring within 30 days after discharge. These estimates were validated by comparing within-hospital death rates with the cohort data (Supplementary Figure 4, for details see “Model validation” in the Supplementary Information). The combinations of age group and principal diagnosis associated with the highest in-hospital mortality rates are in Supplementary Table 4.

For each virus, the estimated number of patients with a recorded death in hospital, and inferred after discharge, are shown in Table 2. Across all viruses, the estimated number of additional deaths was substantially fewer than those recorded during hospitalisation. The largest absolute increase was inferred for SARS-CoV-2 (21.5), while the largest relative increase was estimated for hMPV (12.9%).

**Table 2.** Inferred number of virus-associated deaths during hospitalisation and within 30 days after hospital discharge. Deaths occurring within hospital were estimated using inferred virus-specific community infection probabilities. Additional deaths within 30 days after discharge were estimated using excess mortality rates derived from SNDS data.

| **Virus** | **Inferred deaths in hospital** | **Inferred within 30 days after discharge** | **Total inferred deaths** | **Ratio** |
|---|---|---|---|---|
| **Influenza A** | 256 | 8.2 | 264.2 | 3.2% |
| **Influenza B** | 45 | 1.7 | 46.7 | 3.7% |
| **SARS-CoV-2** | 1412 | 21.5 | 1433.5 | 1.5% |
| **RSV** | 61 | 4.0 | 65.0 | 6.5% |
| **hMPV** | 21 | 2.7 | 23.7 | 12.9% |
| **RVEV** | 86 | 6.6 | 92.6 | 7.7% |
| **ADV** | 3 | 0.3 | 3.3 | 9.6% |
| **PIV** | 16 | 1.5 | 17.5 | 9.2% |

### Overall burden of respiratory viruses

In both unadjusted and adjusted results, the incidence of community-acquired infections generally followed a u-shaped curve, with young children and older adults having the highest incidence of hospital admission and ICU visits (Figure 2, Supplementary Table 5). Among infants aged 0-1 years, RSV was the virus most frequently present at hospital admission and ICU admission, while SARS-CoV-2 in older adults was associated with the greatest mortality burden, despite the exclusion of the 2020/21 and 2021/22 seasons from the analysis.

**Figure 2.**
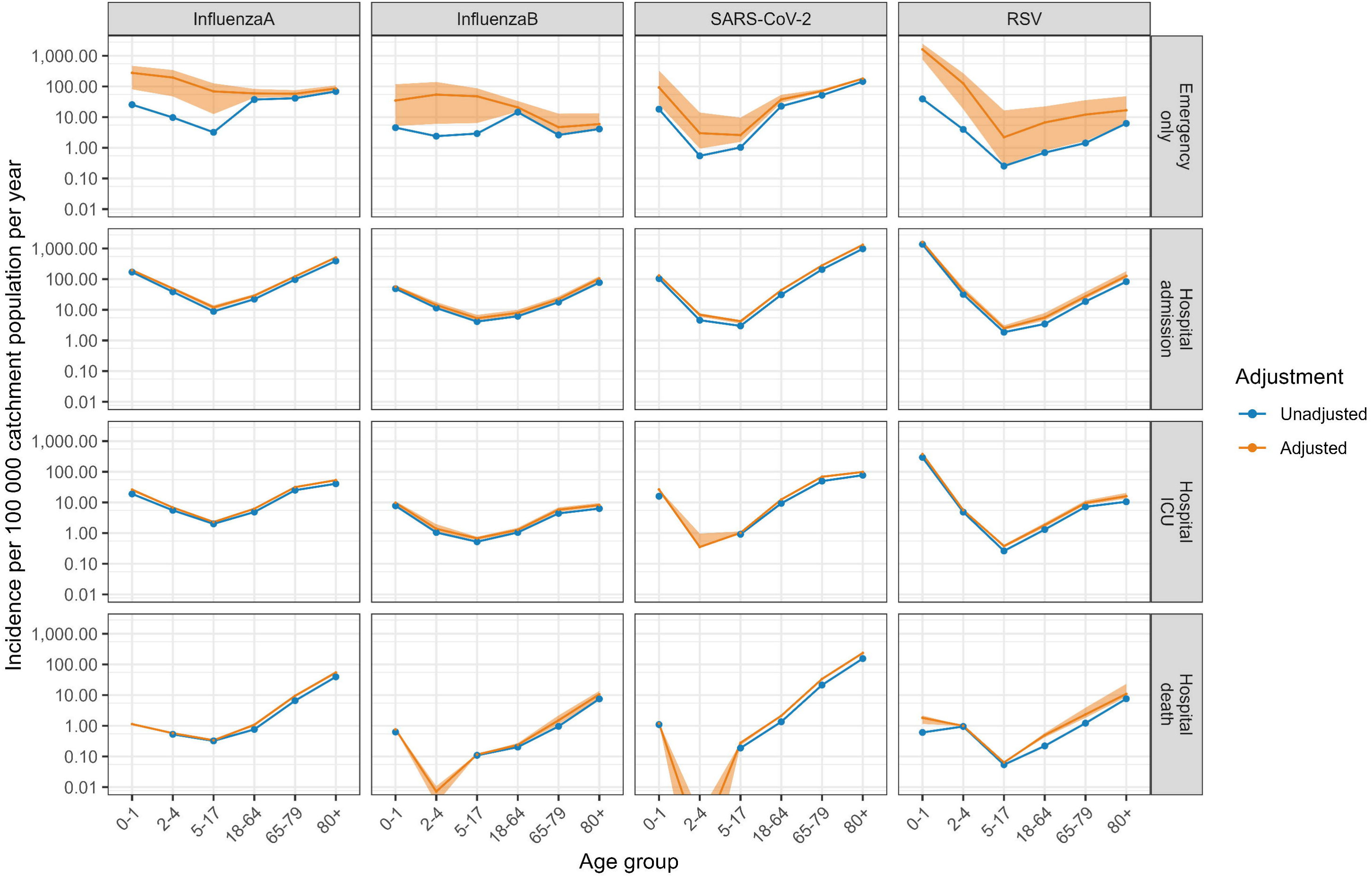
**Unadjusted and adjusted incidence of outcome, by age group and virus.** Row labels indicate the outcome associated with the hospital visit. Shaded areas show the 95% credibility intervals for the adjusted values. Some unadjusted values were zero and therefore removed from the plot. Results for RV/EV, hMPV, ADV and PIV are shown in Supplementary Figure 5. Numerical values corresponding to the hospital admission row are in **Supplementary Table 5**.

Unadjusted incidence was lower for ED only visits, but with large relative adjustments, accompanied by larger uncertainty. For influenza A and B, SARS-CoV-2 and RSV, the largest relative adjustments were in children, while for hMPV, RV/EV, ADV and PIV the largest relative adjustments were in adults (Supplementary Figure 5), reflecting the low testing patterns in these age groups (Figure 1). Uncertainty in the adjusted values was also much larger for hMPV, RV/EV, ADV and PIV (Table 1).

Ratios between adjusted and observed hospital admissions were generally modest (approximately 1.2 to 1.6) for influenza A and B, SARS-CoV-2 and RSV across age groups (Figure 3). Other viruses had relatively modest adjustments in children, but larger adjustments in adults. In ED-only visits all ages in general had large adjustment ratios except for influenza A and SARS-CoV-2 in adults.

**Figure 3.**
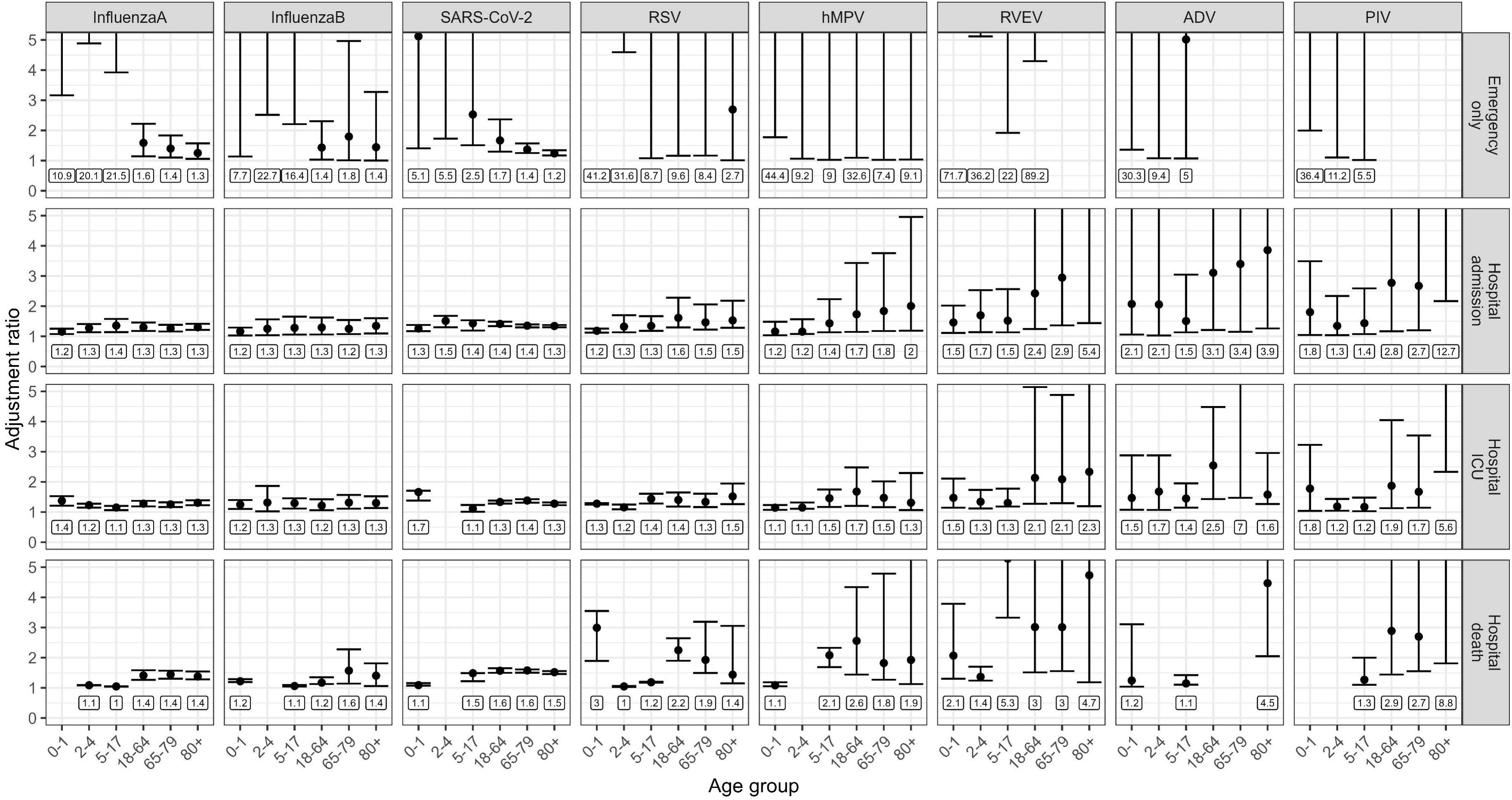
Adjustment ratio between adjusted and unadjusted values, by age group, virus, and outcome. Row labels indicate the outcome associated with the hospital visit. The ratio is the incidence after adjustment over unadjusted incidence. Error bars show the ratios calculated using the 95% credibility intervals for the adjusted estimates. Ratios and limits are only shown up to a maximum of 5 although many exceed this value.

Across seasons, the largest adjustments were observed for SARS-CoV-2 at the peak of the COVID-19 pandemic for all burden outcomes (Supplementary Figure 6). ED only visits experienced relatively large adjustments for most viruses. The size of the adjustments decreased towards the latest period, likely due to increased testing rates. Monthly incidence patterns of hospital admissions demonstrated distinct epidemiological profiles for different viruses. SARS-CoV-2 incidence dominated in adults from 2020 to 2024, but declined to levels comparable with influenza A since then, without a clear seasonal pattern (Supplementary Figure 7). Influenza A and RSV, particularly in young children, showed pronounced seasonal peaks, returning to these in 2023/24 and 2024/25 following pandemic disruption. hMPV also showed seasonal peaks, while RV/EV contributed a more persistent burden throughout the year (Supplementary Figure 8).

Adjustment substantially altered the relative contribution of each individual virus to burden outcomes (Figure 4 and Supplementary Table 6). For influenza A, influenza B and SARS-CoV-2, the relative contribution to all burden outcomes decreased upon adjustment, while the contributions of RV/EV and PIV always increased. The largest redistribution occurred in ED only visits, where the contribution of influenza A decreased from 49.7 to 27.5% after adjustment, while RSV increased from 4.0 to 20.0% and RV/EV from 2.0 to 20.3%. More modest changes were observed for hospital admissions and ICU admissions. SARS-CoV-2 remained the largest contributor to mortality even after adjustment (48.3%), whereas the proportional contribution of RV/EV nearly doubled (8.6 to 15.4%).

**Figure 4.**
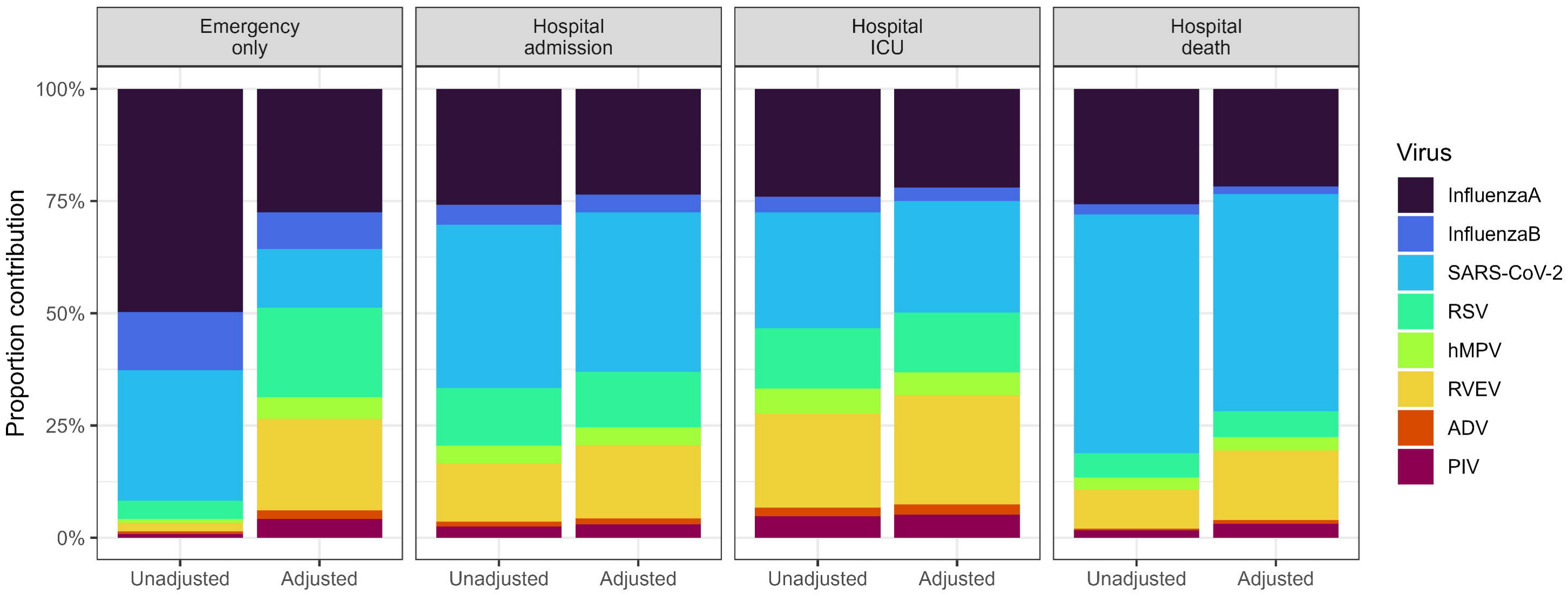
Proportional contribution to different outcomes of different viruses, before and after adjustment. Each panel indicates a different burden outcome. The percentages contributing to this figure are provided in Supplementary Table 6.

Relative contributions by age group (Supplementary Figure 9, Supplementary Table 7) further suggested that the adjustment primarily reduced the relative contribution of SARS-CoV-2, particularly in adults (e.g. in patients 80 years and older it dropped from 56.5% to 51.5% for ED only visits and 63.3% to 59.4% for hospital admissions). There was consistent increase in the relative contribution of RV/EV across age groups and burden outcomes.

### Sensitivity analysis

Sensitivity analyses were performed to test the response of the analysis to our assumptions around admission criteria and co-infections, the length of the admission and suspicion windows, and the inclusion of data in the prediction models. For details, see “Sensitivity analysis” in the Supplementary Information and Supplementary Table 8, Supplementary Table 9, Supplementary Table 10 and Supplementary Table 11.

## Discussion

An examination of testing rates in a hospital respiratory cohort demonstrated major potential gaps in virological test results, compromising accurate estimates of disease burden. Here we present modelling methods to adjust incidence estimates for the partial testing in this population, either where testing did not occur, or was conducted some time after admission. Adjusting for this delayed and absent testing can substantially change the apparent incidence of disease burden associated with different viruses.

The overall burden remained concentrated among the youngest and oldest age groups, both before and after adjustment. However, adjustment consistently reduced the percentage of hospital burden associated with influenza viruses and SARS-CoV-2, while increasing the percentage associated with RSV, RV/EV and other less commonly tested viruses (hMPV, ADV and PIV), with the caveat that for these viruses the uncertainty was very large. Our adjusted burden estimates are more consistent with evidence from systematic reviews of studies in European infants, which identified RSV and RV/EV as the greatest viral contributors to pneumonia ^28^ and ARI ^29^, and with work in older adults which identified RV/EV as a frequent driver of hospitalisation ^30^. Although our adjustments substantially increased the estimated burden attributed to these viruses, particularly RV/EV, the proportional incidence of hMPV, ADV and PIV relative to other viruses remained lower than those reported in studies using systematic testing ^7^. This suggests that our adjustments may still underestimate the contribution of these viruses to hospital burden.

The largest adjustments were observed for ED only visits, suggesting many potential cases not attributed to their causative virus, but with the lack of data also giving rise to large uncertainty in these estimates.

Ratios of adjusted to unadjusted values had a strong age-component, likely attributable to different rates of testing. Adjustment ratios for influenza-associated ED only visits in children were much larger than for adults, while for hospital admissions adults had much larger adjustments than children for RSV, hMPV, ADV and PIV. These findings are consistent with previous burden-adjustment studies. A previous study which used multiplicative adjustment factors estimated such factors at 1.2-1.5 for RSV in infants under 2 years, with older children requiring larger corrections ^13^, a pattern similar to what we observed although with less pronounced differences between paediatric age groups in hospital admission. Reed et al. reported substantially larger adjustment factors for influenza, around 2 for children and exceeding 5 in older adults ^10^. Their analysis was based on data collected between 2010 and 2012, when virological testing was considerably less widespread than during our study period. Consistent with this interpretation, the magnitude of our estimated adjustment decreased over successive seasons in general, which is likely due to improved routine testing rates over time.

This study has several important strengths, beyond the scope of the cohort in terms of duration, breadth and details of patients. First, rather than relying on a single adjustment factor, we developed an integrated adjustment framework that combines complementary sources of information to address different causes of under-ascertainment. The use of the patient’s whole history of virological tests to estimate a probability of infection at admission presents an improvement over binary fixed-time cut-offs which lean in favour of excluding community-acquired infections ^32^. For patients without a timely virological test, we drew upon a wide range of information, most notably ICD-10 diagnostic codes, to predict their probability of infection with a specific virus. Diagnostic codes can be used to effectively estimate respiratory disease burden ^33^. However, diagnostic coding alone can underestimate disease burden ^34^, and the relationship between diagnostic codes and virological confirmation can be inconsistent ^35,36^. Previous studies have also applied machine-learning methods to predict hospital ARI outbreaks from a range of possible diagnostic codes^37^. Our approach extends this work by combining a broader set of ICD-10 codes with additional patient-level information, including biomarkers and bacteriology, to estimate virus-specific infection probabilities among untested patients.

Additionally, we leveraged a large national healthcare database to improve our mortality estimates by considering probabilities of death after discharge. SNDS has previously been used to estimate rates of excess mortality for specific diagnoses, but these analyses have generally relied on ICD-10 codes as direct evidence of disease ^38^ or population-level statistical models ^39^, whereas our methodology combined death rates with virus-specific infection probabilities informed by laboratory data. The wide range of diagnoses associated with high mortality illustrates that severe respiratory virus infections frequently present through complications such as respiratory failure, sepsis, cardiac disease or underlying comorbidities, rather than virus-specific ICD-10 codes alone, suggesting that burden estimates should include laboratory results rather than relying on diagnostic codes alone.

This study combined multiple sources of routinely collected data to compensate for the incomplete virological information that would ideally be obtained through systematic testing of all patients. Consequently, several simplifying assumptions were required and their limitations should be acknowledged.

Firstly, we attributed the burden of disease to virus present at admission, which potentially overestimated contributions as patients may have been admitted for unrelated reasons while carrying a certain respiratory virus. For this reason we restricted our inclusion to patients with an ICD-10 code related to respiratory illness, and also excluded patients with co-detection at admission to prevent hitch-hiking of one virus on a disease caused by another. We acknowledge that our analysis proposes considerable increases in disease burden attributed to RV/EV, and although this can cause severe disease in high risk groups ^40^ is generally considered a common and mild infection.

Secondly, we acknowledge the simplicity of our viral clearance model, with a single clearance rate for each virus regardless of patient characteristics and constant sample prevalence. Similarly, the probability of testing positive among patients uninfected at admission was assumed to remain constant, even though this would aggregate laboratory false positives (which are likely constant) with nosocomial infections (which are probably not). The 3-day admission window for confirmation of infection was the same across all viruses, although relaxing this assumption in sensitivity analysis had little effect on adjusted burden estimates. Previous work applying viral clearance models to simulated data has suggested that, in the absence of very large datasets, disease prevalence may be overestimated ^41^. However, this may be alleviated by combining viral clearance models with a latent class approach which accounts for the test sensitivity at different stages of infection, as we did in this study.

Thirdly, the prediction models for untested patients assumed comparability among tested and untested patients across all hospital services. However, clinicians may preferentially test patients with particular symptoms, risk factors or vaccination status who may have different infection probabilities, introducing residual selection bias that cannot be completely addressed by the available clinical data. The training data combined hospitalisation and ED only visits, despite much lower testing rates for the latter, and differences in assignment of ICD-10 codes: most patients in ED were assigned a single code while hospitalised patients could have many.

This study presents methodology which can be reproduced upon hospital records data to create adjusted burden estimates. For a hospital cohort without this level of clinical detail, where only incidence by season and age group is available, the resulting adjustment ratios may be applied directly in order to adjust estimates of hospital burden.

The introduction of systematic multiplex testing for respiratory viruses in hospital admissions and particularly in emergency departments would fill gaps in surveillance and provide a clearer picture of respiratory virus epidemiology. From a clinical perspective, there is evidence that this would have a positive impact on patient health^42^. However, whether such testing is an appropriate clinical decision would require consideration of the effect of test results on patient outcomes, and whether this was worth the additional cost of the tests. Meanwhile, analytical approaches such as ours provide an important means of generating more accurate burden estimates from routinely collected healthcare data.

## Methods

### Study setting and data sources

We analysed routinely collected clinical and laboratory patient data from the Hospices Civils de Lyon (HCL), a large tertiary university hospital network in a major city in France. Patients were included if they were admitted to any ward or visited the emergency department (ED) at any time between 1 October 2016 and 30 April 2025 and were assigned an (International Classification of Diseases, Tenth Revision) ICD-10 diagnostic code associated with respiratory infection (see Supplementary Information for list of codes). Patients were given the option to opt out from inclusion in the study, and were otherwise included if eligible. Data were extracted from several hospital information systems, and merged using pseudonymised patient identifiers.

### The cohort has been previously described ^43^

Available information included demographic characteristics, admission and discharge dates, diagnostic codes, results of respiratory virus testing using PCR, routine biochemistry and haematology results, and bacteriological culture results. Data on deaths occurring after discharge were obtained from the SNDS for the corresponding years. Catchment population estimates for each age group and year, used as denominators for incidence calculations, were derived from a previous analysis ^44^. As no denominators were provided for emergency visits before 2019, the 2019 values were applied to the earlier years.

Epidemic seasons were defined from 1 September to 31 August. Seasons from 2016/17 to 2024/25 were included for all viruses except SARS-CoV-2, for which seasons 2019/20 to 2024/25 were included. The first and last seasons were incomplete, as data collection began on 1 October 2016 and ended on 30 April 2025. Due to the unusual nature of both testing and virus circulation during the COVID-19 pandemic period, the seasons 2020/21 and 2021/22 were excluded from all analyses which did not explicitly include timelines. Analyses to compare proportional viral burdens were conducted on seasons 2022/23, 2023/24 and 2024/25 in aggregate.

All analyses were conducted in R version 4.4.3 ^45^.

### Definitions

Hospital admissions or emergency visits were counted in terms of hospital stays. A hospital stay was defined as a continuous period of care of any duration within one or more HCL facilities without a gap between dates present in any service. A new stay was defined when at least one day elapsed between discharge and subsequent admission. Each stay potentially consisted of multiple substays defined by a numéro d’admission (NDA) and assigned its own ICD-10 codes.

For the purposes of this study, a community-acquired infection was defined as a respiratory virus infection considered to be present at the time of admission. A respiratory virus was considered confirmed present at admission if a positive sample was obtained within the “admission window” (days 0-2 since admission), to correspond with a frequently-used threshold of 48 hours since admission to define a nosocomial infection ^46^. A wider “suspicion window” of seven days was defined such that any patients with a first virological test during this time, their test results were considered relevant to inferring a community infection. For any patient with no test, or a first test on day 7 or later, their test results were ignored and their viral status at admission inferred from other data. The patient timeline is displayed schematically in Figure 5.

**Figure 5.**
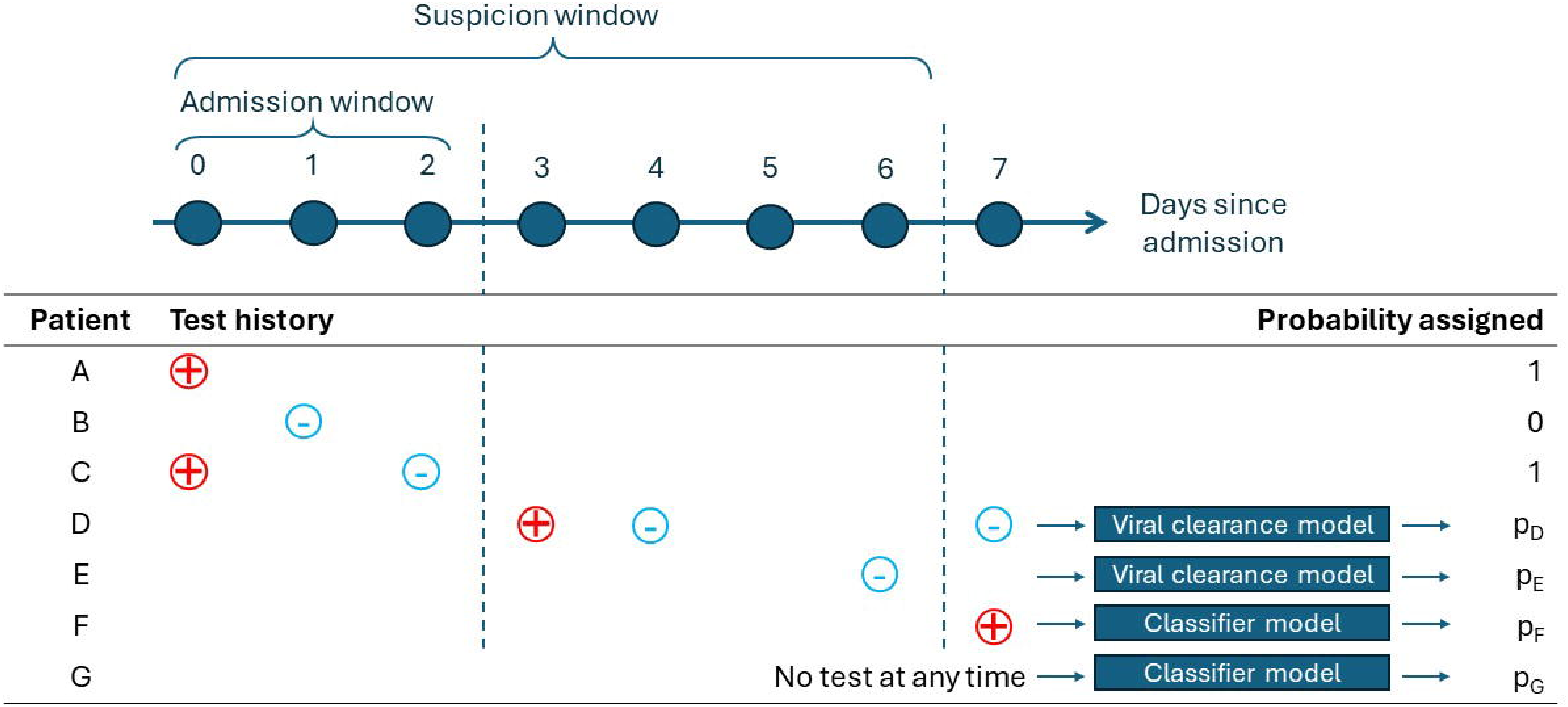
**Schematic showing the admission and suspicion windows in terms of days since admission, and the method of assigning probability to patients depending on the timing of their test history.**

### Attribution of burden outcomes to respiratory viruses

We evaluated four outcomes: i) incidence of ED visits not resulting in hospital admission; ii) incidence of admission to any hospital ward; iii) incidence of intensive care unit (ICU) admissions; and iv) incidence of death during hospitalisation or 30 days after discharge.

Any outcomes were attributed to respiratory viruses estimated to be present at admission, regardless of the duration of hospitalisation. In the unadjusted analysis, outcomes were attributed only to laboratory-confirmed infections identified within the admission window. In the adjusted analysis, outcomes were attributed to the virus according to the probability of community infection as inferred through modelling.

Due to uncertainty about the aetiological cause of hospitalisation, patients with co-infections detected at admission were excluded from the main analysis. Where these patients were included in sensitivity analysis, outcomes were apportioned equally among detected viruses. For example, a patient positive at admission for both influenza and RSV who subsequently died, would contribute 0.5 deaths to each virus-specific burden estimate.

Adjustment ratios were calculated by dividing the overall adjusted values (taking into account late testing adjustment, absent testing adjustment and post-discharge mortality adjustment) by the unadjusted values.

### Adjustment for incomplete ascertainment

Because not all patients underwent respiratory virus testing at admission, ascertainment estimates were adjusted in three stages.

#### 1. Late testing adjustment using latent class viral clearance models

For patients who had acquired the infection before admission, the probability of a positive test was assumed to decline exponentially with time since admission. A latent class model captured the decline in probability of a positive test and was applied to estimate the probability that a patient had had a community infection at admission.

The model probability for a test result *y* (negative=0, positive=1) is defined by: *s,* the probability of testing truly positive on the day of admission; *d,* the daily clearance rate of the virus; and *f,* the probability of a positive test in a patient who was not infected at admission, arising either from laboratory false positivity or from infection acquired after admission (i.e. hospital-acquired infection).

On day *t_y_* of test *y*, the probability of a positive test in a community-infected patient is defined by the viral clearance model in Equation 1:

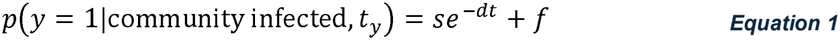

Conversely, the probability of testing positive on day *t_y_* when the patient was not infected at admission remains constant at *f* (Equation 2):

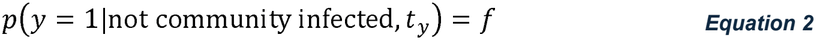

The infection status of each patient at the time of admission was treated as a latent variable, where *q_a_* represents the prevalence of infection at admission in age group *a*. The overall probability of an observed test result *y* on day *t_y_* when the status of the individual is unknown was therefore defined in:

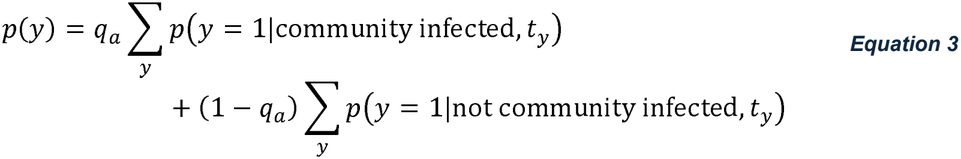

Separate models were fitted for each respiratory virus.

Virus-specific clearance parameters (*s*, *d* and *f*) were first estimated using patients with confirmed infection at admission for whom prevalences *q_a_* were set to 1, using all test results up to 28 days after admission. The likelihood for each set of parameter values was calculated as the product of *p*(*y*) (Equation 3) for every test conducted across all patients. Parameters were inferred using adaptive Markov Chain Monte Carlo (MCMC) implemented in the *FME* package ^47^ in *R* ^45^ with 10,000 iterations.

Posterior estimates which fell within the 99% credibility interval of the highest likelihood were retained to calculate overall final posterior credibility intervals.

After estimating virus-specific clearance parameters, virus- and age-specific prevalences at admission (*q_a_*) were estimated by fitting to all patients with at least one valid test within 28 days after admission. These were inferred using adaptive MCMC with 10,000 iterations. Every 1000 iterations, the virus-specific clearance parameters were updated to their most likely values from those within the previously retained 99% credibility interval. From these posterior values, the maximum likelihood estimates were retained as well as the 95% credibility interval of the posterior distribution.

The fitted viral clearance model was then used to estimate the probability that a patient was infected at admission given their testing history. A 95% credibility interval of infection probability was also calculated for each patient according to the bounds of the estimated parameter values: the low estimate for the patient was calculated using the upper bound of *s* and *f* and the lower bound for *d* and *q_a_*; for the high estimate, the lower bound of *s* and *f* and the upper bound for *d* and *q_a_* were used.

The model was then applied only infer infection status at admission for those patients whose first test for a given virus occurred between days 3 and 6 after admission.

#### 2. Under-testing adjustment using machine-learning classification prediction

For patients for whom no test result was available for a particular virus within the suspicion window, classification models were used to estimate their probability of a community infection at admission.

Machine-learning classification decision tree models using Extreme Gradient Boosting (XGBoost, ^48^) were used to estimate the probability that untested individuals would have received a positive result if tested at admission. Separate models were trained for each virus. The classifier was trained at the level of the substay defined by an NDA, as it was to these periods that patients’ ICD-10 codes were associated. The binary outcome variable indicated whether the patient had at least one positive test for the virus during the substay. Input variables included age group, month and season of admission, ICD-10 diagnostic codes, bacterial species present in pulmonary samples, and routine biochemical (creatine, C-reactive protein, glomerular filtration rate, procalcitonin, glucose, lactate, pCO_2_, pH, pO_2_) and haematological (polynuclear basophils, fibrinogen, leucocytes, lymphocytes, monocytes, myelaemia, platelet count, polynuclear neutrophils, polynuclear eosinophils) biomarkers. For biomarkers, summary statistics including minimum, maximum, mean and number of observations were calculated for each hospitalisation. ICD-10 codes were represented as binary indicator variables. By default, all substays in a patient’s stay were used for training. However, only substays that began within the admission window were used for prediction of the patient’s putative admission test results.

Hyper-parameters were optimised using 5-fold cross-validation. Model performance was evaluated using repeated 10-fold cross-validation with five repeats, and the precision-recall area under the curve (PR-AUC) was used as the primary performance metric because of class imbalance ^49^. The classification model was then trained on 70% of observations (chosen at random with partition by outcome variable), and evaluated on the remaining 30%.

The fitted models were applied to patients who did not undergo testing within 6 days of admission, to generate a predicted probability of a positive test result occurring at admission if testing had been performed. The probability of a positive test for SARS-CoV-2 before the 2019/2020 season was set to zero.

Bootstrap resampling was used to quantify the uncertainty in patient predictions. For each virus, the training dataset was resampled 1000 times with replacement, and the model retrained each time. Predicted probabilities were recalculated for every patient, and the 2.5^th^ and 97.5^th^ percentiles of this distribution were used to define uncertainty bounds.

#### 3. Combining virus-specific probabilities

Patients positive for a single virus within the admission window were assigned a probability of community infection of 1, and all burden outcomes were attributed to this virus. Those with only negative tests during the admission window were assigned an infection probability of 0. For co-detections during the admission window, these patients were excluded in the default analysis, and otherwise attribution was divided equally among the detected viruses. For all other patients, community infection probabilities were obtained from either the viral clearance model (if first tested for that virus on days 3-6) or classification model (if not tested before day 7) (Figure 5).

To ensure that the total probability of community infection did not exceed one across all possible viruses, virus-specific probabilities were normalised. The probability of infection with any respiratory virus was calculated according to Equation 4, where *p*(*v*) is the probability of infection with virus *v*:

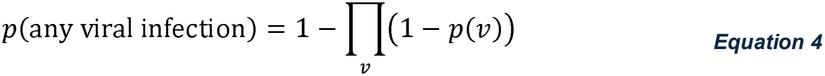

Adjusted probabilities for each virus were then calculated by Equation 5 as proportions of this normalised value:

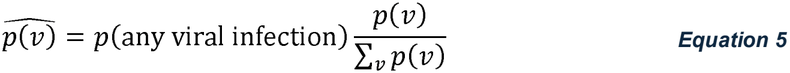

These adjusted probabilities were subsequently used to estimate the virus-specific probability that the patient had acquired a community infection before admission. For each outcome measure, *p̂*(*v*) was then summed across all patients with that outcome to generate adjusted estimates of virus-specific burden.

### Adjustment for deaths occurring after discharge

The records in the cohort provided information on deaths only if they occurred within HCL, and did not capture those who died following discharge, either outside hospital or in a non-HCL facility. To account for deaths occurring after discharge, we used mortality data from SNDS, which provided data on numbers of deaths occurring at any time among patients who had visited HCL. Patient-level linkage between the HCL dataset and SNDS was not possible, so we estimated overall mortality rates during the 30 days following discharge from HCL specific diagnoses. For each age group *a* and principal diagnostic category *c*, the 30-day mortality rate was calculated as the number of deaths within this window for patients with *a* and *c*, divided by the total number of individual patient’s stays at HCL with *a* and *c*. In order to account for background mortality, population mortality rates for age group *a* ^50^ were subtracted from the 30-day period (with a lower limit of zero). This approach was validated by comparing within-hospital death rates from SNDS and from the hospital cohort (see “Model validation” in the Supplementary Information).

Each patient was then assigned a mortality probability, being 1 if they died in hospital, 0 if they were readmitted at a future date, and the corresponding post-discharge mortality probability in all other cases. An individual’s contribution to the mortality burden estimate for a given virus was determined by the product of their estimated probability of community infection, and their probability of death.

### Sensitivity analysis

Four sensitivity analyses were conducted to assess the robustness of the burden estimates to key modelling assumptions.

Firstly, the primary analysis treated admissions separated by at least one day as independent stays. In sensitivity analysis, readmissions occurring within 30 days of discharge were instead considered the same stay, regardless of the patient’s viral status at readmission. Under the alternative assumption, virus attribution was based only on viruses identified during the first admission, while subsequent hospital admissions, ICU admissions and deaths including those occurring during the 30-day period were attributed to the virus(es) present at the initial admission.

Secondly, the primary analysis excluded co-infections, while in sensitivity analysis these patients were included.

Thirdly, the primary analysis assumed an admission window of 3 days, and a suspicion window of 7 days, so in sensitivity analysis we evaluated alternative admission windows (1, 2, 4 and 5 days), and a suspicion window of 10 days.

Fourthly, in the primary analysis all ICD-10 codes were used for classification, and all substays were used for training the classifier model even if they did not start within the admission window. In alternative analyses, virus-specific codes (see Supplementary Information) were excluded from both training and prediction data, and substays beginning after the admission window (already excluded from the prediction data) were excluded from the training data.

## Data Availability

The respiratory cohort data are available from the Department of Health Data at the HCL, but restrictions apply to the availability of these data, which were used under license for the current study, and so are not publicly available. Data are however available with the permission of the Department of Health Data.

https://github.com/CERPLyon/BURD

## Acknowledgments

We would like to thank all the patients who participated in this cohort study, clinical staff who provided care and recorded data, hospital administrators and data managers.

## Declarations

### Ethics approval and consent to participate

The research on data from the HCL received authorisation from the Commission Nationale de l’Informatique et des Libertés (CNIL) number 923273 on 06/11/2023, decision DR-2023-239 reference TD/MJT/AR2318905. Approval was provided in accordance with the Declaration of Helsinki. Requirement for individual patient consent was waived in favour of an opt-out system whereby the details of the inclusion criteria for patients were published at least one month before their use and patients could therefore request to have their data excluded. Data from the SNDS did not require specific ethical approval but the use of data was registered with the Health Data Hub on 08/07/2026 under dossier number 32501038.

## Competing interests

G.S. has received funding from a Sanofi research grant as part of a joint program with the French National Research Agency (ANR). M.C.N. reports grants from Sanofi, and personal fees from Pfizer and Sanofi.

## Funding

This analysis was supported by the VIRESP Chaire Industrielle program under the grant ANR-23-CHIN-0002–01, a jointly funded program by the ANR and Sanofi.

## Availability of data and materials

The R code used to produce the analysis and all the figures is available at https://github.com/CERPLyon/BURD

## Authors’ contributions

G.S. conceived the principal analysis, conducted the analysis, drafted and finalised the manuscript. A.-B.D. extracted and analysed the SNDS data. C.N.A.C. implemented the creation of the respiratory cohort. J.-P.C., P.V. and J.-S.C. provided scientific input on the methodology. D.M. extracted biomarker data and provided scientific input on the methodology. A.G., A.B., V.E. M.B.-D. implemented the creation of the respiratory cohort. L.J., C.D. and C.C. implemented the creation of the respiratory cohort, provided scientific input on the methodology and edited the manuscript. M.C.N. provided scientific input on the methodology, and oversaw the creation of the respiratory cohort and edited the manuscript. All authors read and approved the final manuscript.

## Bibliography

1. Bender, R. G. et al. Global, regional, and national incidence and mortality burden of non-COVID-19 lower respiratory infections and aetiologies, 1990–2021: a systematic analysis from the Global Burden of Disease Study 2021. Lancet Infect. Dis. 24, 974–1002 (2024).

2. Chow, E. J., Uyeki, T. M. & Chu, H. Y. The effects of the COVID-19 pandemic on community respiratory virus activity. Nat. Rev. Microbiol. 21, 195–210 (2023).

3. Cohen, J. Will viral interference hold off the tripledemic? Science 378, 814–815 (2022).

4. Brault, A. et al. Effect of nirsevimab on hospitalisations for respiratory syncytial virus bronchiolitis in France, 2023-24: a modelling study. Lancet Child Adolesc. Health 8, 721–729 (2024).

5. Chauvel, C. et al. Changes in Respiratory Syncytial Virus-Associated Hospitalisations Epidemiology After Nirsevimab Introduction in Lyon, France. Influenza Other Respir. Viruses 18, e70054 (2024).

6. Kalayci, F. et al. Increased risk during winter: common respiratory viruses and clinical outcomes in hospitalized children. BMC Infect. Dis. 25, 563 (2025).

7. Li, T. et al. Epidemiology of human respiratory tract infection in Chongqing, China after COVID-19–based on surveillance data encompassing 17 respiratory pathogens. Front. Cell. Infect. Microbiol. 15, 1567341 (2025).

8. Shi, T. et al. The Etiological Role of Common Respiratory Viruses in Acute Respiratory Infections in Older Adults: A Systematic Review and Meta-analysis. J. Infect. Dis. 222, S563–S569 (2020).

9. Shirreff, G. et al. Seasonality and Co-Detection of Respiratory Viral Infections Among Hospitalised Patients Admitted With Acute Respiratory Illness-Valencia Region, Spain, 2010-2021. Influenza Other Respir. Viruses 18, e70017 (2024).

10. Reed, C. et al. Estimating influenza disease burden from population-based surveillance data in the United States. PloS One 10, e0118369 (2015).

11. Reed, C. et al. Estimated Influenza Illnesses and Hospitalizations Averted by Vaccination — United States, 2013–14 Influenza Season. Morb. Mortal. Wkly. Rep. 63, 1151–1154 (2014).

12. Kostova, D. et al. Influenza Illness and Hospitalizations Averted by Influenza Vaccination in the United States, 2005–2011. PLOS ONE 8, e66312 (2013).

13. Arriola, C. S. et al. Estimated Burden of Community-Onset Respiratory Syncytial Virus-Associated Hospitalizations Among Children Aged <2 Years in the United States, 2014-15. J. Pediatr. Infect. Dis. Soc. 9, 587–595 (2020).

14. Angulo, F. J., Finelli, L. & Swerdlow, D. L. Estimation of US SARS-CoV-2 Infections, Symptomatic Infections, Hospitalizations, and Deaths Using Seroprevalence Surveys. JAMA Netw. Open 4, e2033706 (2021).

15. Millman, A. J. et al. Improving Accuracy of Influenza-Associated Hospitalization Rate Estimates. Emerg. Infect. Dis. 21, 1595–1601 (2015).

16. Nuttens, C. et al. Estimation of General Practitioner Visits, Hospitalizations and Deaths Attributable to Respiratory Syncytial Virus and Influenza Virus, and Costs Associated With Hospitalizations, in Older Adults in France From 2010 to 2020. Open Forum Infect. Dis. 12, ofaf735 (2025).

17. Reeves, R. M. et al. Respiratory syncytial virus in adults aged ≥ 50 years in France: a database and time-series modelling analysis (2014–2020). Infection 10.1007/s15010-026-02799-7 (2026) doi:10.1007/s15010-026-02799-7.

18. Schanzer, D. L., Saboui, M., Lee, L., Nwosu, A. & Bancej, C. Burden of influenza, respiratory syncytial virus, and other respiratory viruses and the completeness of respiratory viral identification among respiratory inpatients, Canada, 2003-2014. Influenza Other Respir. Viruses 12, 113–121 (2018).

19. Rozenbaum, M. H. et al. Incidence of Respiratory Syncytial Virus Infection in Older Adults: Limitations of Current Data. Infect. Dis. Ther. 12, 1487–1504 (2023).

20. Liotti, F. M., et al. Detection of Respiratory Viruses Other Than SARS-CoV-2 in a Large Hospital Laboratory in Rome, Italy, During the Seasons 2016–2017 to 2022–2023. Influenza Other Respir. Viruses 19, e70079 (2025).

21. Halabi, K. C. et al. Clinical and socioeconomic burden of rhinoviruses/enteroviruses in the community. Influenza Other Respir. Viruses 16, 891–896 (2022).

22. Gil, E., Roy, S., Best, T., Hatcher, J. & Breuer, J. Increasing rhinovirus prevalence in paediatric intensive care patients since the SARS-CoV2 pandemic. J. Clin. Virol. 166, 105555 (2023).

23. Lei, J. et al. Incidence of Human Metapneumovirus Among Older Adults in 10 High-Income Countries: A Systematic Literature Review, Meta-analysis, and Modeling Study. Open Forum Infect. Dis. 12, ofaf373 (2025).

24. Branche, A. R. & Edwards, K. M. Review: Knowledge Gained and Gaps in Understanding in the 25 Years Since Human Metapneumovirus Was First Identified as a Cause of Human Disease. J. Infect. Dis. 232, S1–S9 (2025).

25. Gao, Y. et al. Epidemiological Characteristics of Human Parainfluenza Viruses Infections — China, 2019–2023. China CDC Wkly. 6, 235–241 (2024).

26. Han, S. et al. Multicenter analysis of epidemiological and clinical features of pediatric acute lower respiratory tract infections associated with common human coronaviruses in China, 2014–2019. Virol. J. 20, 229 (2023).

27. Umuhoza, T., Oyugi, J., Mancuso, J. D., Ahmed, A. & Bulimo, W. D. Morbidity burden, seasonality and factors associated with the human respiratory syncytial virus, human parainfluenza virus, and human adenovirus infections in Kenya. IJID Reg. 1, 72–78 (2021).

28. Pratt, M. T. G. et al. Prevalence of respiratory viruses in community-acquired pneumonia in children: a systematic review and meta-analysis. *Lancet Child Adolesc*. Health 6, 555–570 (2022).

29. Mapindra, M. P. et al. Prevalence of common respiratory viruses of infants with respiratory tract infections in European countries in the past decade: a systematic review and meta-analysis comparing between the pre-COVID-19, pandemic, and post-COVID-19 periods. Eur. J. Pediatr. 185, 401 (2026).

30. Hansen, C. L. et al. Hospitalizations and deaths from major respiratory viruses in the US: An ensemble time series modeling study, 2016–2025. J. Infect. 93, 106811 (2026).

31. Sharp, A. et al. Estimating the burden of adult hospital admissions due to RSV and other respiratory pathogens in England. Influenza Other Respir. Viruses 16, 125–131 (2022).

32. Wilson, N. J., Grima, A. A., Lee, C. E. & Fisman, D. N. Healthcare-associated COVID-19 in Ontario, Canada: case classification and relative mortality. BMC Infect. Dis. 26, 1287 (2026).

33. Lomholt, F. K., Møller, K. L., Nielsen, J., Valentiner-Branth, P. & Vestergaard, L. S. Surveillance of severe acute respiratory infections using ICD-10 diagnosis codes and national electronic health records, Denmark, 2022 to 2024. Eurosurveillance 30, 2400801 (2025).

34. Hansen, C. L., Chaves, S. S., Demont, C. & Viboud, C. Mortality Associated With Influenza and Respiratory Syncytial Virus in the US, 1999-2018. JAMA Netw. Open 5, e220527 (2022).

35. Agyei-Manu, E. et al. Characteristics of influenza, SARS-CoV-2, and RSV surveillance systems that utilise ICD-coded data: a systematic review. J. Glob. Health 15, 04177 (2025).

36. Mira-Iglesias, A. et al. Accuracy of ICD Influenza Discharge Diagnosis Codes in Hospitalized Adults From the Valencia Region, Spain, in the Pre-COVID-19 Period 2012/2013 to 2017/2018. Influenza Other Respir. Viruses 19, e70069 (2025).

37. Amin, D. & Vellinga, A. Utilising unsupervised machine learning to predict outbreaks of respiratory tract infections in acute Irish hospitals (2016-2021). Public Health Pract. 11, 100748 (2026).

38. Moulaire, P. et al. Hospitalisation for acute heart failure and in-hospital mortality before, during and after the COVID-19 pandemic in France: a nationwide cohort study from 2013 to 2024. BMJ Public Health 4, (2026).

39. Lemaitre, M. et al. Estimating the burden of influenza-related and associated hospitalizations and deaths in France: An eight-season data study, 2010-2018. Influenza Other Respir. Viruses 16, 717–725 (2022).

40. Greenberg, S. B. Respiratory Consequences of Rhinovirus Infection. Arch. Intern. Med. 163, 278–284 (2003).

41. Cong, B. et al. A Bayesian latent-class model framework to estimate disease burden of respiratory syncytial virus using imperfect and heterogeneous laboratory diagnostic data. 2026.03.24.26349146 Preprint at 10.64898/2026.03.24.26349146 (2026).

42. Clark, T. W. et al. Rapid multiplex PCR for respiratory viruses reduces time to result and improves clinical care: Results of a systematic review and meta-analysis. J. Infect. 86, 462–475 (2023).

43. Chauvel, C. et al. Epidemiology of acute respiratory infections in adult patients in Hospices Civils de Lyon, France, between October 2016 and April 2025. 2026.11.04.26367246 Preprint at 10.64898/2026.11.04.26367246 (2026).

44. Shirreff, G. et al. Estimation of hospital catchment populations using data on patient hospital use in France. 2026.04.28.26351911 Preprint at 10.64898/2026.04.28.26351911 (2026).

45. R Core Team. R: A Language and Environment for Statistical Computing. (R Foundation for Statistical Computing, Vienna, Austria, 2025).

46. Vanhems, P., Landelle, C. & Bénet, T. Toward a Standardized Definition of Healthcare-Associated Influenza? Infect. Control Hosp. Epidemiol. 35, 1074– 1075 (2014).

47. Soetaert, K. & Petzoldt, T. Inverse Modelling, Sensitivity and Monte Carlo Analysis in R Using Package FME. J. Stat. Softw. 33, 1–28 (2010).

48. Chen, T., et al. XGBoost: Extreme Gradient Boosting. 10.32614/CRAN.package.xgboost (2026).

49. Saito, T. & Rehmsmeier, M. The Precision-Recall Plot Is More Informative than the ROC Plot When Evaluating Binary Classifiers on Imbalanced Datasets. PLoS ONE 10, e0118432 (2015).

50. INSEE. Probability of dying − Demographic balance sheet 2023 | Insee. https://www.insee.fr/en/statistiques/7748162?sommaire=7751503 (2023).

