## Supplementary Information for "*Estimating the hospital burden of* respiratory viruses after adjustment for partial virological testing"

### Enrolment details

Patients were enrolled if they were assigned an ICD-10 diagnostic code associated with a respiratory infection (having a viral, bacterial, fungal or non-specified cause) as principal or related diagnosis at discharge. Patients with any of the following exact ICD-10 codes met the criteria for enrolment: J09, J13, J14, J22, J44.0, A48.1, B01.2, B05.2, B25.0, B37.1, B38.0, B39.0, B40.0, B41.0, B42.0, B44.0, B45.0, B46.0, B58.3, B59, U071.0, U071.1. In addition, patients were enrolled if they received a code beginning with the following characters: J10, J11, J12, J15, J16, J17, J18, J20, J21, J85, J86, P23.

### Virus-specific codes

The following ICD-10 codes, which represent infections with specific named viruses, were usually included in the training and testing data in the machine-learning classifier model, but were removed for some alternative sensitivity analysis: J09, J10, J100, J101, J110, J111, J118, J120, J121, J122, J123, J204, J205, J206, J210, J211, U071, U0710, U0711, U0714.

### Model validation

#### Latent class viral clearance models

Parameter estimates are presented in Supplementary Table 1, with model fits shown in Supplementary Figure 1 (applied to known community infections) and Supplementary Figure 2 (applied to all patients tested up to day 28 after admission). Across viruses, estimated test sensitivity at admission was high (0.94-1.00), false-positive probabilities were close to zero, and daily viral clearance rates varied, with the fastest decline estimated for hCoV (Supplementary Table 1).

Supplementary Table 1. Parameter estimates for virus clearance models.
For each virus (rows), the value (and 95% credibility interval) for each parameter estimated in the model. Prevalence values at admission were estimated for each age group.

| **Virus** | **Sensitivity at admission (*s*)** | **Daily clearance rate (*d*)** | **Positive probability in non-community infected (*f*)** | **Prevalence**  **0-1 years old** | **Prevalence**  **2-4 years old** | **Prevalence**  **5-17 years old** | **Prevalence**  **18-64 years old** | **Prevalence**  **65-79 years old** | **Prevalence**  **80+ years old** |
| --- | --- | --- | --- | --- | --- | --- | --- | --- | --- |
| **Influenza A** | 0.990 (0.986,0.993) | 0.040 (0.033,0.047) | 0.00023 (5.34e-08,0.033) | 0.069 (0.069,0.069) | 0.240 (0.240,0.240) | 0.175 (0.175,0.175) | 0.193 (0.193,0.193) | 0.126 (0.126,0.126) | 0.130 (0.130,0.130) |
| **Influenza B** | 0.995 (0.988,0.998) | 0.046 (0.032,0.070) | 0.000296 (3.98e-06,0.036) | 0.018 (0.017,0.023) | 0.067 (0.059,0.067) | 0.136 (0.136,0.148) | 0.071 (0.063,0.071) | 0.020 (0.020,0.022) | 0.026 (0.025,0.026) |
| **SARS-CoV-2** | 0.964 (0.954,0.973) | 0.035 (0.030,0.040) | 0.000263 (1.37e-06,0.061) | 0.066 (0.066,0.072) | 0.043 (0.039,0.057) | 0.055 (0.055,0.077) | 0.115 (0.114,0.122) | 0.167 (0.156,0.180) | 0.206 (0.197,0.218) |
| **RSV** | 0.994 (0.990,0.997) | 0.032 (0.025,0.041) | 8.38e-05 (5.06e-06,0.037) | 0.502 (0.502,0.502) | 0.320 (0.320,0.320) | 0.061 (0.061,0.061) | 0.045 (0.045,0.045) | 0.033 (0.033,0.033) | 0.058 (0.058,0.058) |
| **hMPV** | 0.988 (0.975,0.996) | 0.051 (0.036,0.072) | 4.46e-05 (6.33e-06,0.035) | 0.091 (0.091,0.091) | 0.101 (0.101,0.101) | 0.075 (0.075,0.075) | 0.033 (0.033,0.033) | 0.036 (0.036,0.036) | 0.043 (0.043,0.043) |
| **RVEV** | 0.982 (0.974,0.988) | 0.031 (0.024,0.039) | 4.17e-05 (4.51e-06,0.037) | 0.357 (0.357,0.357) | 0.307 (0.307,0.307) | 0.249 (0.249,0.249) | 0.145 (0.145,0.145) | 0.129 (0.129,0.129) | 0.118 (0.118,0.118) |
| **ADV** | 0.938 (0.904,0.968) | 0.042 (0.020,0.071) | 1.13e-05 (2.77e-06,0.038) | 0.075 (0.068,0.083) | 0.075 (0.069,0.106) | 0.036 (0.032,0.048) | 0.016 (0.010,0.019) | 0.006 (0.005,0.010) | 0.010 (0.005,0.017) |
| **PIV** | 0.984 (0.961,0.995) | 0.040 (0.022,0.064) | 0.000222 (7.74e-06,0.037) | 0.077 (0.077,0.077) | 0.105 (0.105,0.105) | 0.043 (0.043,0.043) | 0.032 (0.032,0.032) | 0.038 (0.038,0.038) | 0.081 (0.081,0.081) |
| **hCoV** | 0.966 (0.916,0.992) | 0.081 (0.050,0.121) | 0.000188 (3.3e-07,0.036) | 0.101 (0.101,0.101) | 0.098 (0.098,0.098) | 0.176 (0.176,0.176) | 0.095 (0.095,0.095) | 0.098 (0.098,0.098) | 0.124 (0.124,0.124) |

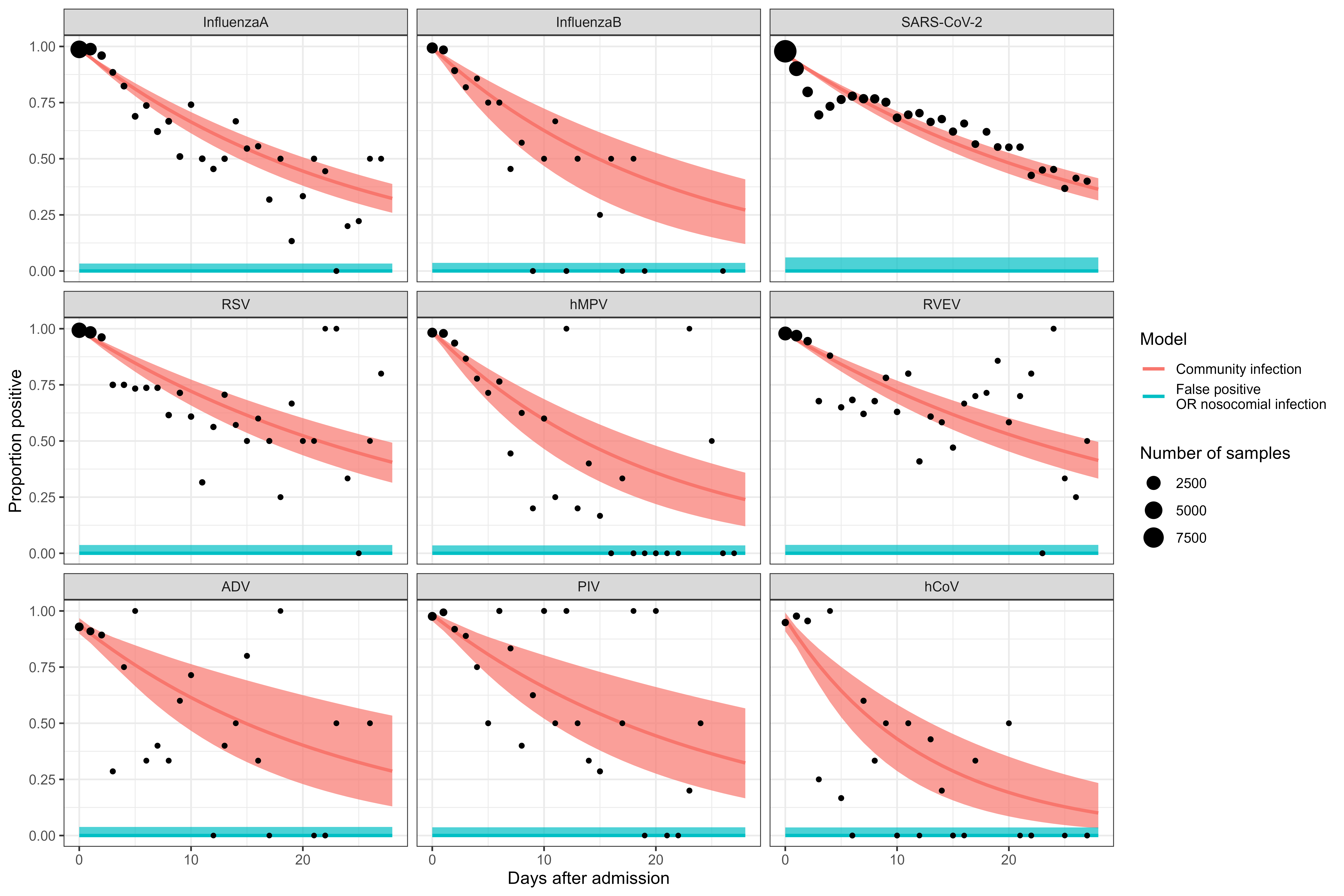

Supplementary Figure 1. Virus clearance models showing the probability of a positive test over time since admission among those with a confirmed community infection.

The models for true community infection (i.e. infection present on days 0-2 after admission, red line) and false positive rate (i.e. positive tests in patients not infected at admission, blue line) shown against observed average positivity values by day after admission (black points) among those with known community infection. The shaded areas represent the 95% credibility interval of the estimated parameter values.

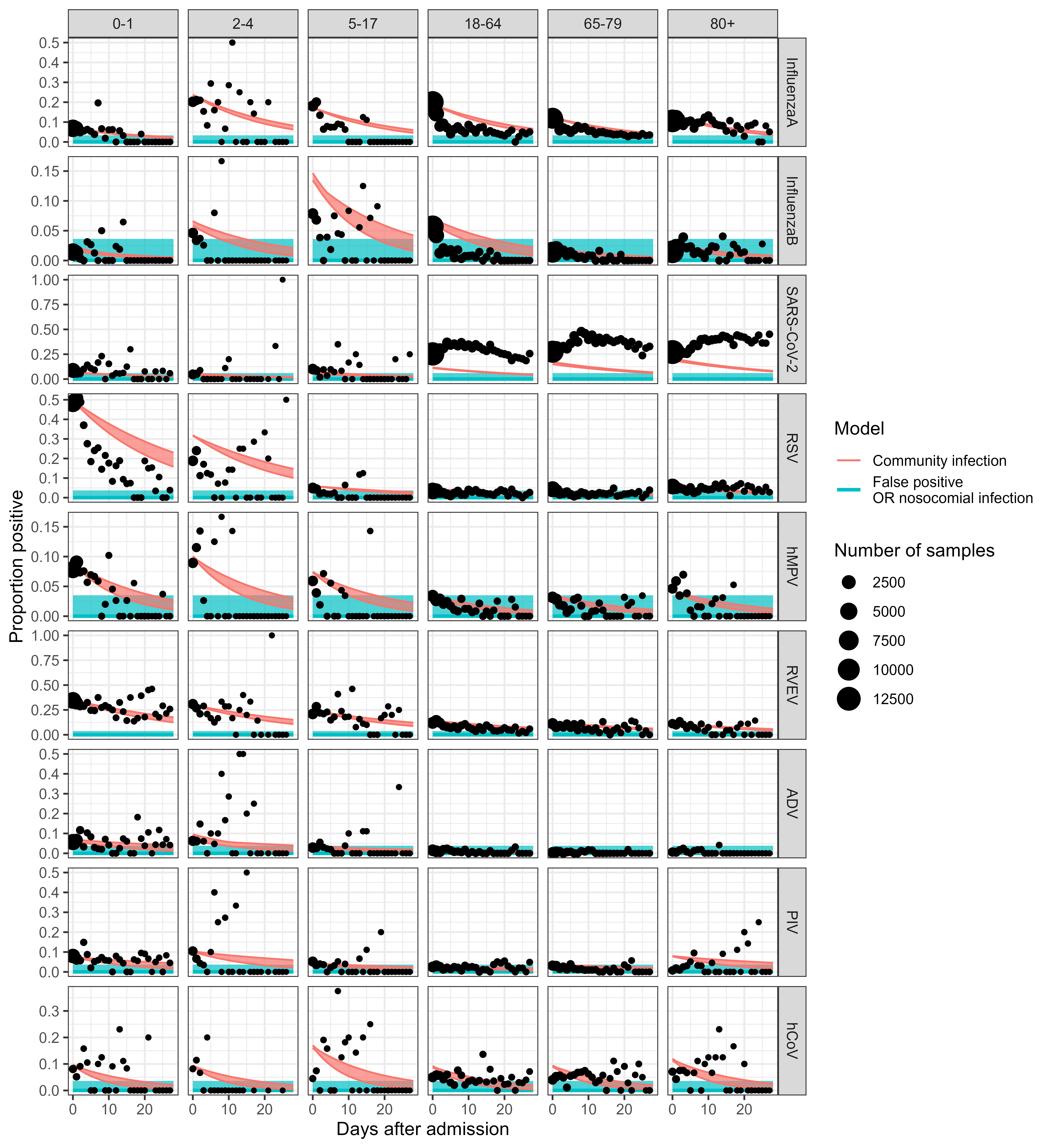

Supplementary Figure 2. Virus clearance models showing the probability of a positive test over time since admission among all patients with at least one test within 28 days after admission.

The models for true community infection (i.e. infection present on days 0-2 after admission, red line) and false positive rate (i.e. positive tests in patients not infected at admission, blue line) shown against observed average positivity values by day after admission (black points) among all patients. The shaded areas represent the 95% credibility interval of the estimated parameter values.

#### Machine-learning classification models

For validation purposes, prediction probabilities for patients with confirmed positive tests, confirmed negative tests and those untested were plotted (Supplementary Figure 3). In most cases the models demonstrate good discrimination between positive and negative test results, with patients testing positive typically assigned probabilities close to 1 and those testing negative had probabilities close to 0, while untested patients also had probability distributions close to 0. However for hCoV this was not the case, as even patients testing positive for the virus at admission were estimated low probability of a positive test. Performance was consistent across repeated cross-validation analyses, with relatively high mean Precision-Recall Area Under the Curve (PR-AUC) compared with the average test positivity (ratio ranging between 2.3 and 16.1), and low standard deviation of PR-AUC, indicating stable predictive performance (Supplementary Table 2).

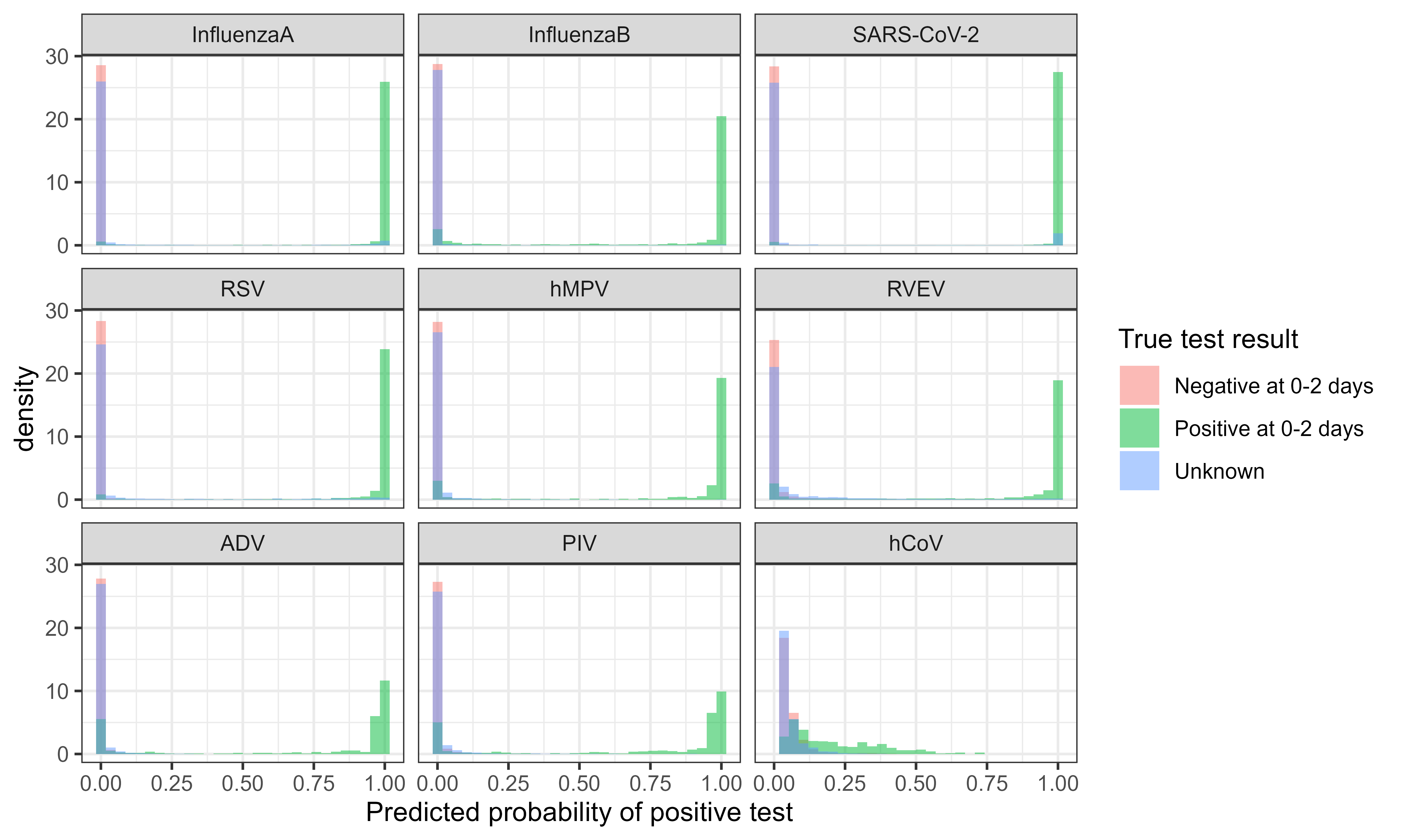

Supplementary Figure 3. Performance of classification models in predicting respiratory virus positivity at admission among tested and untested patients, and those with unknown viral status.

Distribution of predicted test results among those with negative (red) and positive (green) tests during the first 3 days after admission, and those who had no test within 6 days (unknown, blue).

Supplementary Table 2. Average test positivity for each virus across all hospital stays, compared with the mean and the standard deviation of Precision-Recall Area Under the Curve (PR-AUC) across 5 repeats.

| **Virus** | **Test positivity** | **Mean PR-AUC** | **Standard deviation PR-AUC** | **Mean PR-AUC/ test positivity** |
| --- | --- | --- | --- | --- |
| **Influenza A** | 0.130 | 0.857 | 0.016 | 6.576 |
| **Influenza B** | 0.028 | 0.454 | 0.077 | 16.084 |
| **SARS-CoV-2** | 0.272 | 0.928 | 0.010 | 3.407 |
| **RSV** | 0.143 | 0.903 | 0.013 | 6.329 |
| **hMPV** | 0.051 | 0.666 | 0.049 | 13.157 |
| **RVEV** | 0.204 | 0.668 | 0.037 | 3.272 |
| **ADV** | 0.032 | 0.172 | 0.098 | 5.311 |
| **PIV** | 0.047 | 0.395 | 0.053 | 8.475 |
| **hCoV** | 0.065 | 0.151 | 0.039 | 2.312 |

Supplementary Table 3. Most important variables in the XGBoost model for each virus used to classify community infection probability for untested patients. For each virus, all variables which provided a contribution of more than 0.015 are presented. A contribution can be positive or negative towards the classification of the virus. Descriptions are provided for the ICD-10 diagnostic codes.

| **Virus** | **Rank** | **Contribution** | **Variable** | **Description** |
| --- | --- | --- | --- | --- |
| InfluenzaA | 1 | 0.262 | J09 | ICD-10: Influenza due to identified novel influenza A virus with pneumonia |
|  | 2 | 0.187 | J100 | ICD-10: Influenza with pneumonia, seasonal influenza virus identified |
|  | 3 | 0.088 | J101 | ICD-10: Flu due to other identified influenza virus with other respiratory manifestation |
|  | 4 | 0.088 | J108 | ICD-10: Influenza with other manifestations, seasonal influenza virus identified |
|  | 5 | 0.044 | relativeWeek | Week relative to December 31st |
|  | 6 | 0.040 | Season | Runs from September to August |
|  | 7 | 0.028 | J118 | ICD-10: Influenza with other manifestations, virus not identified |
|  | 8 | 0.017 | J111 | ICD-10: Flu due to unidentified influenza virus with other respiratory manifestation |
| InfluenzaB | 1 | 0.220 | Season | Runs from September to August |
|  | 2 | 0.071 | J108 | ICD-10: Influenza with other manifestations, seasonal influenza virus identified |
|  | 3 | 0.069 | J101 | ICD-10: Flu due to other identified influenza virus with other respiratory manifestation |
|  | 4 | 0.069 | relativeWeek | Week relative to December 31st |
|  | 5 | 0.067 | J100 | ICD-10: Influenza with pneumonia, seasonal influenza virus identified |
|  | 6 | 0.038 | J09 | ICD-10: Influenza due to identified novel influenza A virus with pneumonia |
|  | 7 | 0.036 | Age group |  |
|  | 8 | 0.018 | J118 | ICD-10: Influenza with other manifestations, virus not identified |
| SARS-CoV-2 | 1 | 0.688 | U0710 | ICD-10: COVID-19, confirmed |
|  | 2 | 0.020 | Season | Runs from September to August |
| RSV | 1 | 0.455 | J210 | ICD-10: Acute bronchiolitis due to respiratory syncytial virus |
|  | 2 | 0.131 | J121 | ICD-10: Respiratory syncytial virus pneumonia |
|  | 3 | 0.055 | relativeWeek | Week relative to December 31st |
|  | 4 | 0.053 | J205 | ICD-10: Acute bronchitis due to respiratory syncytial virus |
|  | 5 | 0.029 | Age group |  |
|  | 6 | 0.025 | Season | Runs from September to August |
|  | 7 | 0.018 | J219 | ICD-10: Acute bronchiolitis, unspecified |
|  | 8 | 0.018 | B974 | ICD-10: Respiratory syncytial virus causing diseases classified elsewhere |
| hMPV | 1 | 0.291 | J123 | ICD-10: Human metapneumovirus pneumonia |
|  | 2 | 0.244 | J211 | ICD-10: Acute bronchiolitis due to human metapneumovirus |
|  | 3 | 0.048 | relativeWeek | Week relative to December 31st |
|  | 4 | 0.023 | Season | Runs from September to August |
|  | 5 | 0.017 | J208 | ICD-10: Acute bronchitis due to other specified organisms |
| RVEV | 1 | 0.114 | J206 | ICD-10: Acute bronchitis due to rhinovirus |
|  | 2 | 0.069 | relativeWeek | Week relative to December 31st |
|  | 3 | 0.066 | Age group |  |
|  | 4 | 0.051 | J218 | ICD-10: Acute bronchiolitis due to other specified organisms |
|  | 5 | 0.036 | J128 | ICD-10: Other viral pneumonia |
|  | 6 | 0.029 | Season | Runs from September to August |
| ADV | 1 | 0.283 | J120 | ICD-10: Adenoviral pneumonia |
|  | 2 | 0.050 | relativeWeek | Week relative to December 31st |
|  | 3 | 0.049 | Age group |  |
|  | 4 | 0.034 | Season | Runs from September to August |
|  | 5 | 0.017 | GLUC_min | Glucose - minimum |
|  | 6 | 0.015 | GLUC_median | Glucose - median |
| PIV | 1 | 0.226 | J122 | ICD-10: Parainfluenza virus pneumonia |
|  | 2 | 0.089 | relativeWeek | Week relative to December 31st |
|  | 3 | 0.034 | Season | Runs from September to August |
|  | 4 | 0.032 | J218 | ICD-10: Acute bronchiolitis due to other specified organisms |
|  | 5 | 0.020 | Age group |  |
|  | 6 | 0.018 | EOSI_median | Polynuclear eosinophils - median |
|  | 7 | 0.018 | LYMP_min | Lymphocytes - minimum |
|  | 8 | 0.016 | CRP_min | C-reactive protein - minimum |
| hCoV | 1 | 0.191 | relativeWeek | Week relative to December 31st |
|  | 2 | 0.185 | Season | Runs from September to August |
|  | 3 | 0.029 | PCO2_min | pCO2 - minimum |
|  | 4 | 0.025 | PCO2_mean | pCO2 - mean |
|  | 5 | 0.024 | NEUT_median | Neutrophils - median |
|  | 6 | 0.018 | LACT_median | Lymphocytes - median |
|  | 7 | 0.018 | FIBR_min | Fibrinogen - minimum |
|  | 8 | 0.017 | CRP_median | C-reactive protein - median |
|  | 9 | 0.017 | J14 | ICD-10: Pneumonia due to Hemophilus influenzae |
|  | 10 | 0.016 | MONO_mean | Monocytes - mean |
|  | 11 | 0.015 | NEUT_min | Neutrophils - minimum |
|  | 12 | 0.015 | PCT_mean | Procalcitonin - mean |
|  | 13 | 0.015 | LYMP_min | Lymphocytes - minimum |

#### Post-discharge death rates

To validate the dataset which would be used for estimating death rates after discharge, we first verified that in-hospital mortality rates stratified by age group, year and principal diagnosis were comparable between the HCL cohort and the HCL patients in the SNDS data (Supplementary Figure 4). In each dataset the within-hospital mortality rate was calculated as the number of deaths in hospital for patients with *a* and *c*, divided by the total number of individual patient’s stays at HCL with *a* and *c*. Strong concordance was observed across all age groups (Pearson correlation ≥0.92), supporting the use of SNDS mortality data to estimate death rates after discharge among this cohort of patients. The combinations of age group and principal diagnosis associated with the highest in-hospital mortality rates are in Supplementary Table 4.

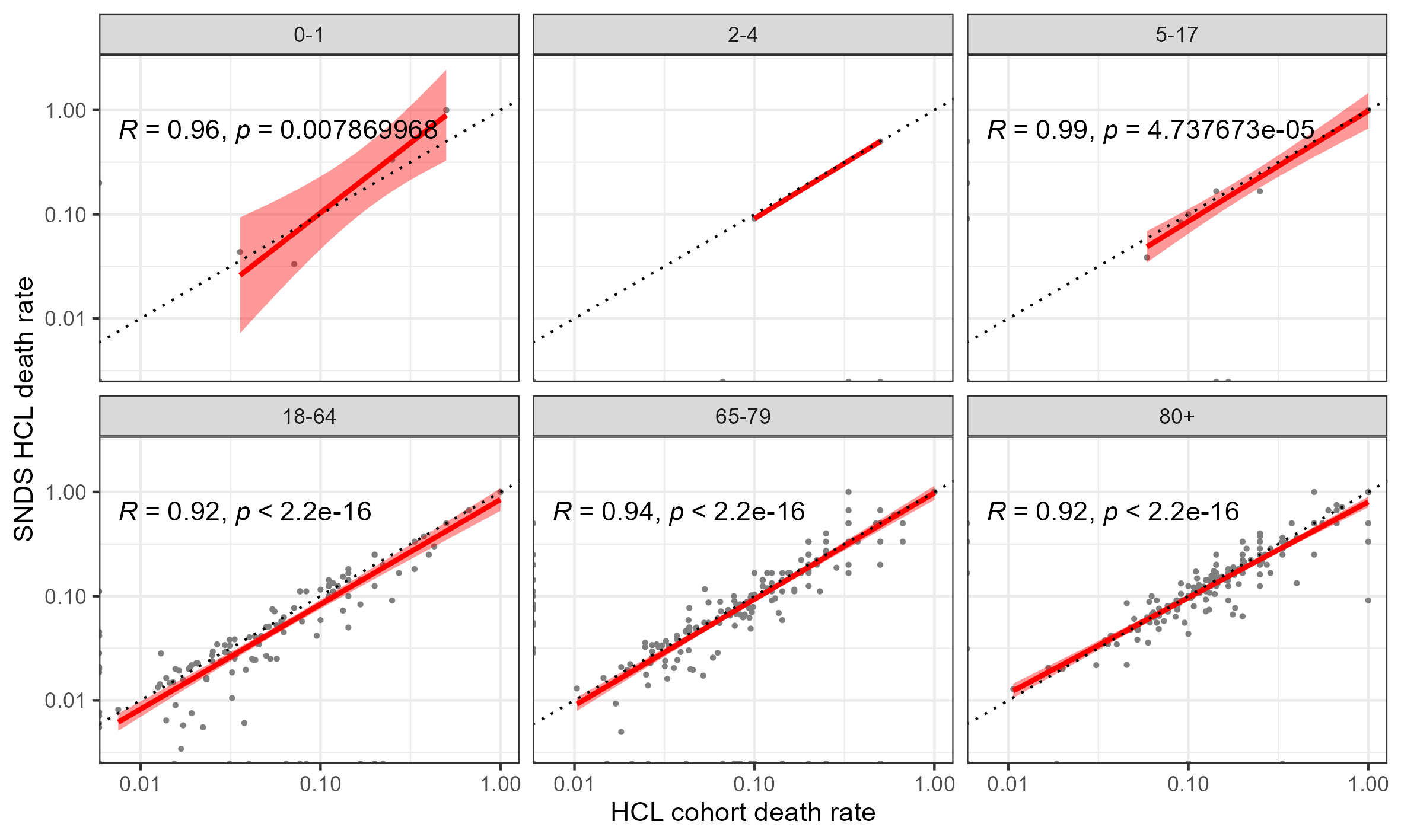

Supplementary Figure 4. Validation of in-hospital deaths rates by comparing the HCL data with data from SNDS by year and age group.
Within-hospital death rates for each age group and principal diagnosis at HCL (x-axis) were calculated as number of deaths recorded over the number of patients with that age and diagnosis, in the current study. Within-hospital death rates for patients at HCL as recorded in SNDS were calculated similarly (y-axis). The dotted line indicates the line of equality between the two, the red line and shaded area represent the spearman correlation between them and the 95% confidence intervals, respectively. The pearson correlation co-efficient and p-value are indicated on each panel.

Supplementary Table 4. The highest estimated proportion of patients dying in hospital, or within 30 days after discharge from HCL, by principal diagnosis and age group.
Within-hospital death rates were estimated from the HCL cohort, and death rates within 30 days after discharge were estimated from SNDS. Among age-group and principal diagnosis combinations with at least 50 instances in the HCL cohort, the table shows the 40 with the highest within-hospital death rates.

| **Rank** | **Principal diagnosis** | **Description of principle diagnosis** | **Age group** | **Death rate**  **in hospital** | **Death rate within 30 days** |
| --- | --- | --- | --- | --- | --- |
| 1 | Z515 | Palliative care | 65-79 | 0.690 | 0.116 |
| 2 | Z515 | Palliative care | 80+ | 0.685 | 0.000 |
| 3 | Z515 | Palliative care | 18-64 | 0.579 | 0.140 |
| 4 | R572 | Septic shock | 65-79 | 0.457 | 0.038 |
| 5 | J80 | Acute respiratory distress syndrome | 65-79 | 0.427 | 0.003 |
| 6 | J9600 | Acute respiratory failure, unsp w hypoxia or hypercapnia | 80+ | 0.367 | 0.000 |
| 7 | R572 | Septic shock | 18-64 | 0.331 | 0.016 |
| 8 | J80 | Acute respiratory distress syndrome | 18-64 | 0.324 | 0.014 |
| 9 | J152 | Pneumonia due to staphylococcus | 65-79 | 0.240 | 0.044 |
| 10 | J9601 | Acute respiratory failure with hypoxia | 80+ | 0.232 | 0.000 |
| 11 | C920 | Acute myeloblastic leukaemia | 18-64 | 0.231 | 0.012 |
| 12 | J9600 | Acute respiratory failure, unsp w hypoxia or hypercapnia | 65-79 | 0.229 | 0.055 |
| 13 | I5019 | Left ventricular failure: Unspecified | 80+ | 0.225 | 0.000 |
| 14 | J690 | Pneumonitis due to inhalation of food and vomit | 80+ | 0.192 | 0.000 |
| 15 | J9600 | Acute respiratory failure, unsp w hypoxia or hypercapnia | 18-64 | 0.184 | 0.040 |
| 16 | J9601 | Acute respiratory failure with hypoxia | 65-79 | 0.180 | 0.028 |
| 17 | J690 | Pneumonitis due to inhalation of food and vomit | 65-79 | 0.179 | 0.069 |
| 18 | I5009 | Congestive heart failure, with left ventricular ejection fraction [LVEF] unspecified | 80+ | 0.175 | 0.000 |
| 19 | C341 | Malignant neoplasm: Upper lobe, bronchus or lung | 65-79 | 0.170 | 0.000 |
| 20 | U0710 | COVID-19, confirmed | 80+ | 0.170 | 0.000 |
| 21 | S7200 | Fracture of neck of femur: Part unspecified | 80+ | 0.149 | 0.000 |
| 22 | J158 | Pneumonia due to other specified bacteria | 80+ | 0.131 | 0.000 |
| 23 | J13 | Pneumonia due to Streptococcus pneumoniae | 80+ | 0.117 | 0.000 |
| 24 | S7210 | Fracture of femur: Trochanteric fracture, unspecified | 80+ | 0.115 | 0.000 |
| 25 | J159 | Unspecified bacterial pneumonia | 80+ | 0.113 | 0.000 |
| 26 | C341 | Malignant neoplasm: Upper lobe, bronchus or lung | 18-64 | 0.110 | 0.005 |
| 27 | I501 | Left ventricular failure, unspecified | 80+ | 0.103 | 0.000 |
| 28 | I509 | Heart failure, unspecified | 80+ | 0.101 | 0.000 |
| 29 | J181 | Lobar pneumonia, unspecified organism | 80+ | 0.101 | 0.000 |
| 30 | J188 | Other pneumonia, unspecified organism | 80+ | 0.101 | 0.000 |
| 31 | J690 | Pneumonitis due to inhalation of food and vomit | 18-64 | 0.100 | 0.032 |
| 32 | J9601 | Acute respiratory failure with hypoxia | 18-64 | 0.100 | 0.036 |
| 33 | I269 | Pulmonary embolism without acute cor pulmonale | 80+ | 0.100 | 0.000 |
| 34 | J100 | Influenza with pneumonia, seasonal influenza virus identified | 80+ | 0.099 | 0.000 |
| 35 | I500 | Congestive heart failure | 80+ | 0.098 | 0.000 |
| 36 | U0710 | COVID-19, confirmed | 65-79 | 0.095 | 0.007 |
| 37 | I5000 | Congestive heart failure, with a left ventricular ejection fraction [LVEF] greater than or equal to 50% | 80+ | 0.089 | 0.000 |
| 38 | N10 | Acute pyelonephritis | 80+ | 0.079 | 0.000 |
| 39 | I500 | Congestive heart failure | 65-79 | 0.078 | 0.010 |
| 40 | J159 | Unspecified bacterial pneumonia | 65-79 | 0.077 | 0.017 |

### Supplementary results

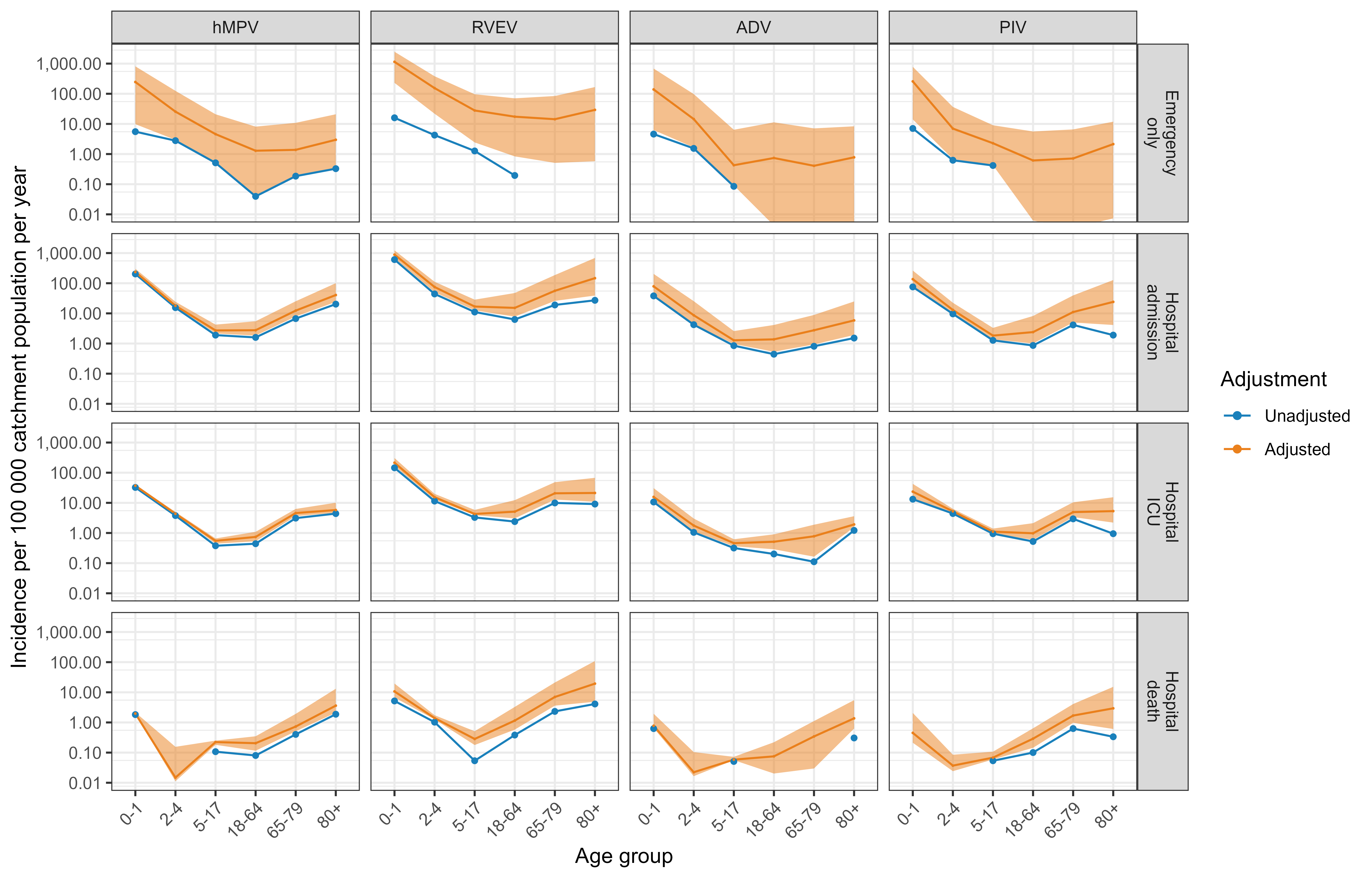

Supplementary Figure 5. Unadjusted and adjusted incidence by age group and outcome, for hMPV, RV/EV, ADV and PIV.
Row labels indicate the outcome associated with the hospital visit. Shaded areas show the 95% credibility intervals for the adjusted values. Some unadjusted values were zero and therefore removed from the plot. Numerical values for hospital admission are in Supplementary Table 5.

Supplementary Table 5. Unadjusted and adjusted incidence of hospital admissions by virus and age group.
Incidence values for hospital admissions per 100,000 population per year. The low and high CI columns show the 95% credibility intervals for the adjusted values.

| **Virus** | **Age group** | **Incidence unadjusted** | **Adjusted** | **Low CI** | **High CI** |
| --- | --- | --- | --- | --- | --- |
| **InfluenzaA** | 0-1 | 169.72 | 196.37 | 182.70 | 212.77 |
|  | 2-4 | 38.62 | 49.29 | 43.88 | 54.39 |
|  | 5-17 | 8.87 | 12.03 | 10.10 | 13.99 |
|  | 18-64 | 22.18 | 28.86 | 26.13 | 32.31 |
|  | 65-79 | 96.80 | 122.42 | 112.30 | 133.80 |
|  | 80+ | 390.90 | 509.02 | 474.44 | 553.08 |
| **InfluenzaB** | 0-1 | 48.76 | 56.60 | 50.14 | 62.90 |
|  | 2-4 | 11.40 | 14.27 | 11.83 | 17.83 |
|  | 5-17 | 4.13 | 5.28 | 4.37 | 6.82 |
|  | 18-64 | 6.15 | 7.95 | 6.53 | 9.98 |
|  | 65-79 | 17.74 | 22.17 | 19.06 | 27.33 |
|  | 80+ | 77.25 | 104.02 | 84.64 | 123.64 |
| **SARS-CoV-2** | 0-1 | 104.08 | 131.20 | 121.91 | 143.33 |
|  | 2-4 | 4.57 | 6.91 | 5.94 | 7.67 |
|  | 5-17 | 2.98 | 4.26 | 3.56 | 4.58 |
|  | 18-64 | 30.92 | 43.69 | 41.39 | 45.91 |
|  | 65-79 | 206.51 | 279.44 | 267.80 | 288.05 |
|  | 80+ | 976.44 | 1311.99 | 1268.98 | 1343.72 |
| **RSV** | 0-1 | 1366.61 | 1618.30 | 1535.94 | 1715.76 |
|  | 2-4 | 31.75 | 41.99 | 36.00 | 53.98 |
|  | 5-17 | 1.86 | 2.50 | 2.20 | 3.10 |
|  | 18-64 | 3.45 | 5.57 | 4.47 | 7.88 |
|  | 65-79 | 18.60 | 27.21 | 22.76 | 38.28 |
|  | 80+ | 82.75 | 126.44 | 106.21 | 180.44 |
| **hMPV** | 0-1 | 203.25 | 235.78 | 210.57 | 301.47 |
|  | 2-4 | 15.51 | 17.93 | 16.73 | 24.30 |
|  | 5-17 | 1.90 | 2.72 | 2.15 | 4.24 |
|  | 18-64 | 1.59 | 2.76 | 1.83 | 5.47 |
|  | 65-79 | 6.71 | 12.34 | 7.90 | 25.21 |
|  | 80+ | 20.25 | 40.59 | 24.02 | 100.40 |
| **RVEV** | 0-1 | 608.42 | 887.87 | 676.80 | 1228.92 |
|  | 2-4 | 44.15 | 74.89 | 50.24 | 111.72 |
|  | 5-17 | 11.10 | 16.85 | 12.57 | 28.47 |
|  | 18-64 | 6.28 | 15.21 | 7.80 | 47.36 |
|  | 65-79 | 19.02 | 56.04 | 25.94 | 186.48 |
|  | 80+ | 27.11 | 147.15 | 38.99 | 690.06 |
| **ADV** | 0-1 | 37.98 | 78.70 | 40.21 | 203.79 |
|  | 2-4 | 4.21 | 8.67 | 4.33 | 25.41 |
|  | 5-17 | 0.85 | 1.28 | 0.96 | 2.59 |
|  | 18-64 | 0.44 | 1.37 | 0.54 | 4.12 |
|  | 65-79 | 0.81 | 2.75 | 0.93 | 8.87 |
|  | 80+ | 1.52 | 5.85 | 1.91 | 24.85 |
| **PIV** | 0-1 | 75.51 | 136.10 | 78.82 | 263.51 |
|  | 2-4 | 9.62 | 12.96 | 10.00 | 22.50 |
|  | 5-17 | 1.27 | 1.83 | 1.37 | 3.30 |
|  | 18-64 | 0.86 | 2.39 | 1.01 | 8.19 |
|  | 65-79 | 4.14 | 11.06 | 4.97 | 39.41 |
|  | 80+ | 1.90 | 24.05 | 4.12 | 127.55 |

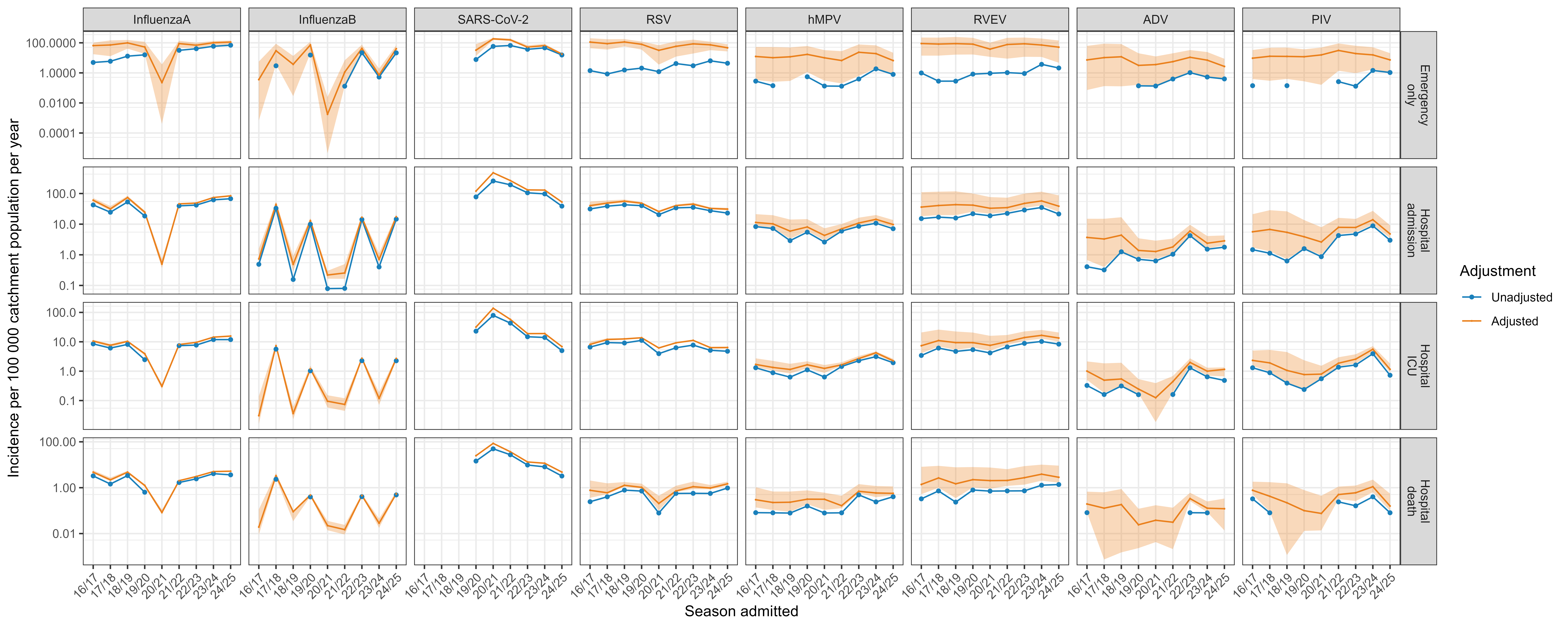

Supplementary Figure 6. Unadjusted and adjusted incidence of outcome, by season and virus.

Row labels indicate the outcome associated with the hospital visit. Shaded areas show the 95% credibility intervals for the adjusted values. Some unadjusted values were zero and therefore removed from the plot.

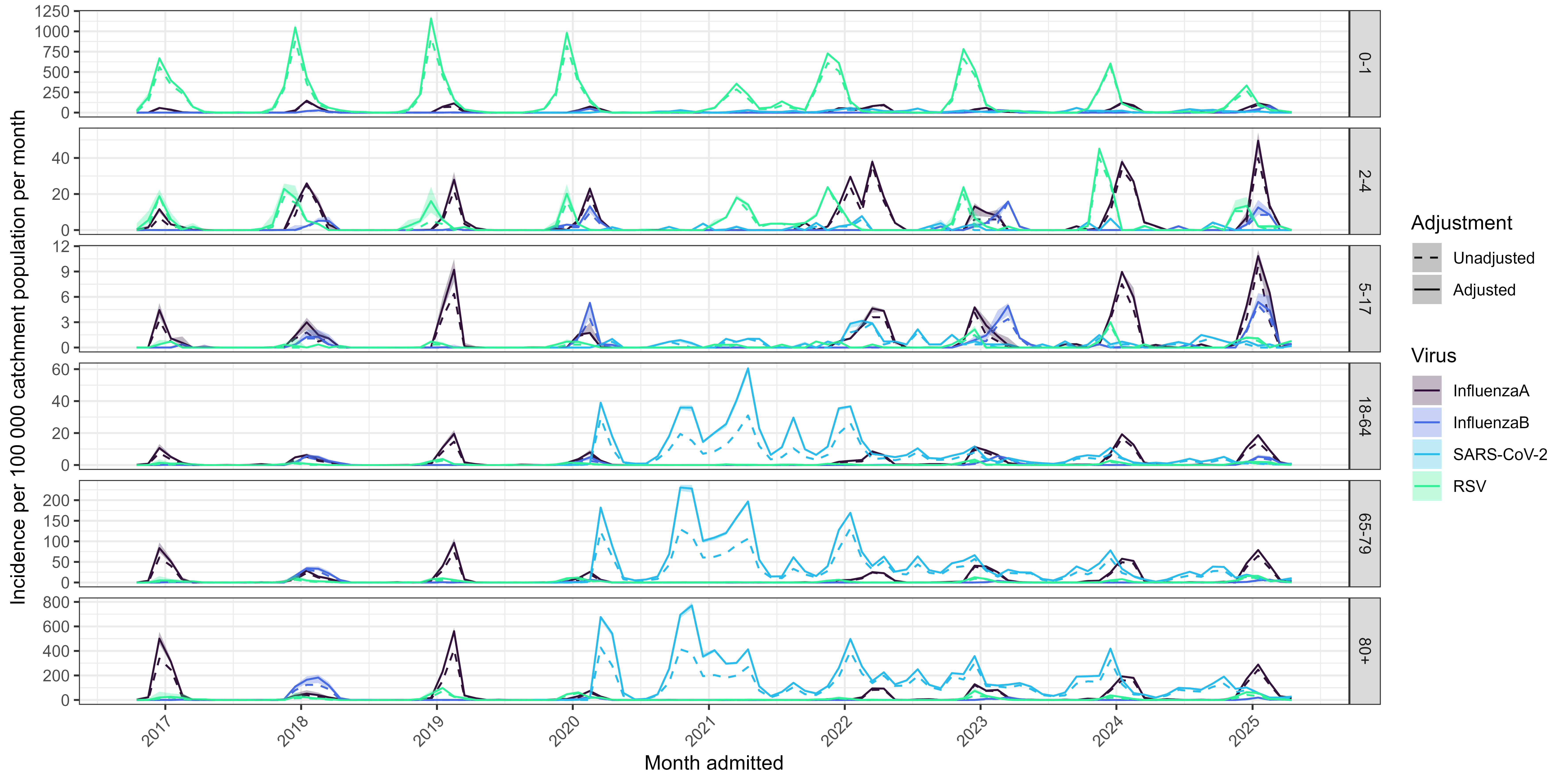

Supplementary Figure 7. Unadjusted and adjusted incidence of hospital admissions per month, by virus, and age group.

Dashed lines indicate the unadjusted incidence values, and solid lines indicate the values after adjustment, with the shaded area indicating the 95% credibility intervals of the adjusted values.

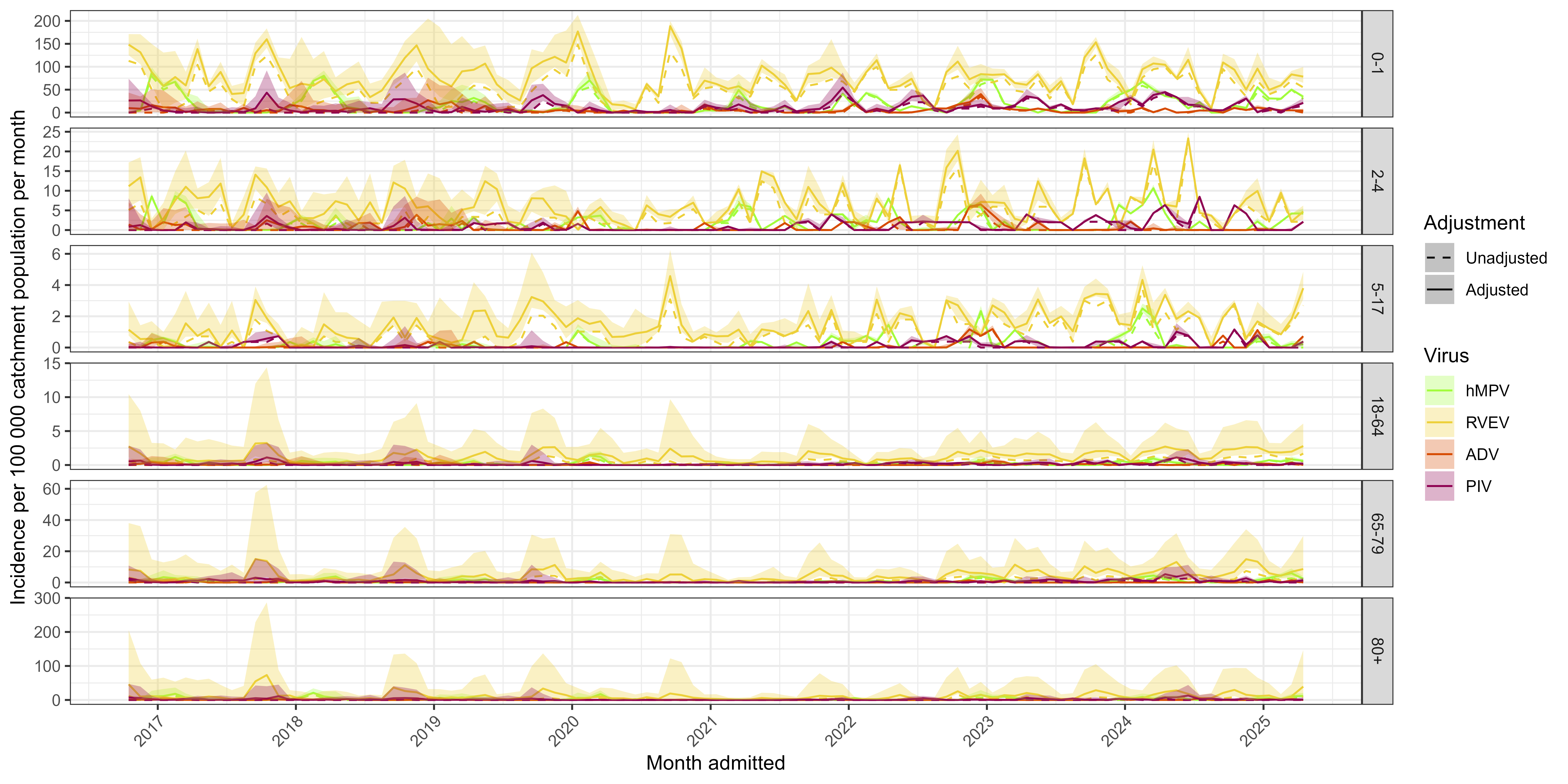

Supplementary Figure 8. Unadjusted and adjusted incidence of hospital admissions per month, by virus, and age groups for hMPV, RV/EV, ADV and PIV.

Dashed lines indicate the unadjusted incidence values, and solid lines indicate the values after adjustment, with the shaded area indicating the 95% credibility intervals of the adjusted values.

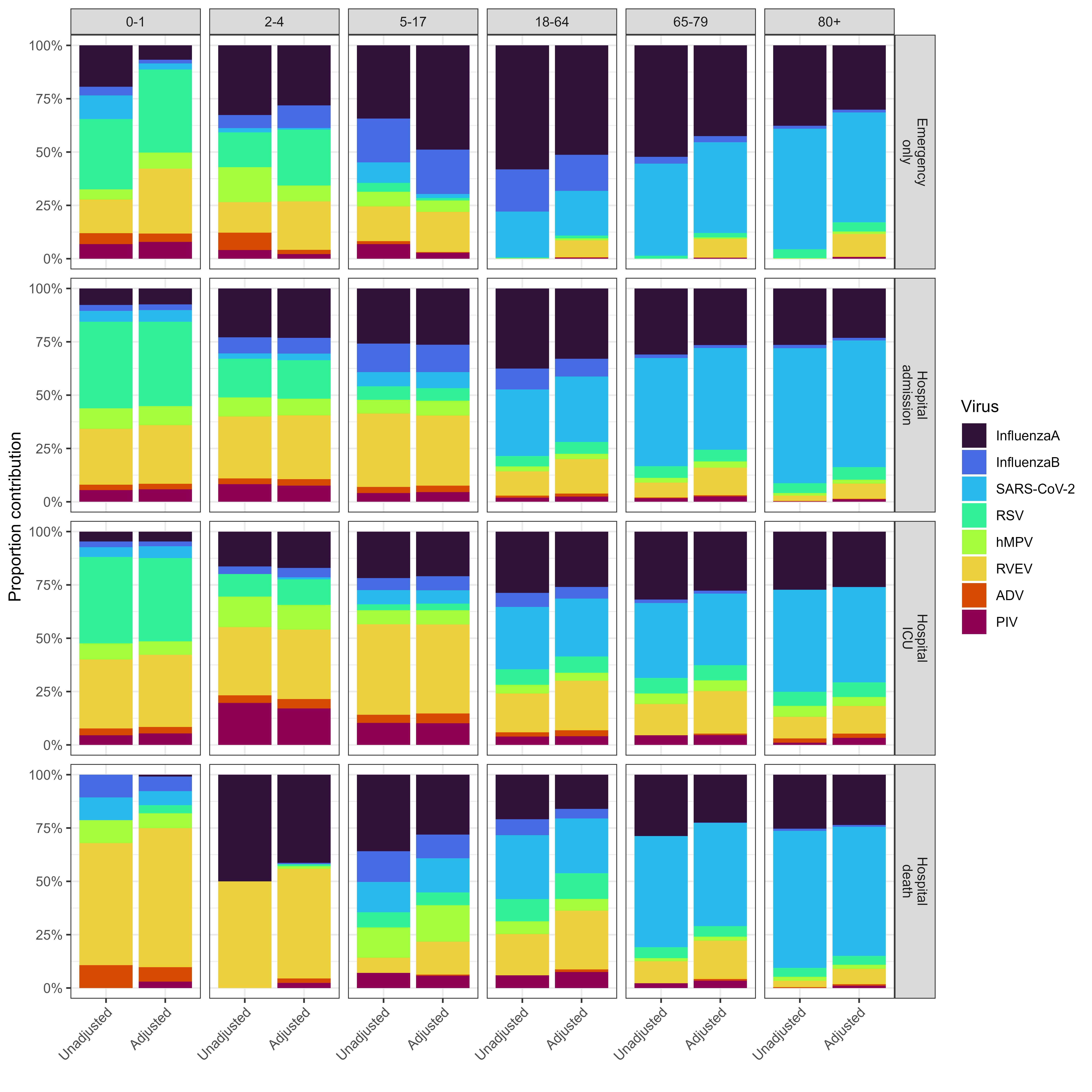

Supplementary Figure 9. Proportional contribution to different outcomes of different viruses, by age group, before and after adjustment.
The rows indicate the outcomes associated with the hospital visit, and the columns the age groups. The percentages contributing to this figure are provided in Supplementary Table 7.

Supplementary Table 6. Proportional contribution to the incidence of each outcome by different viruses, before and after adjustment.

| **Burden** | **Virus** | **Unadjusted** | **Adjusted** |
| --- | --- | --- | --- |
| **ED only** | Influenza A | 49.7% | 27.5% |
|  | Influenza B | 12.9% | 8.1% |
|  | SARS-CoV-2 | 29.1% | 13.1% |
|  | RSV | 4.0% | 20.0% |
|  | hMPV | 0.9% | 4.8% |
|  | RVEV | 2.0% | 20.3% |
|  | ADV | 0.6% | 2.0% |
|  | PIV | 0.8% | 4.1% |
| **Hospital admission** | Influenza A | 25.8% | 23.5% |
|  | Influenza B | 4.4% | 3.9% |
|  | SARS-CoV-2 | 36.4% | 35.6% |
|  | RSV | 12.9% | 12.3% |
|  | hMPV | 4.0% | 4.0% |
|  | RVEV | 12.9% | 16.3% |
|  | ADV | 1.1% | 1.3% |
|  | PIV | 2.5% | 3.0% |
| **ICU admission** | Influenza A | 24.0% | 21.9% |
|  | Influenza B | 3.5% | 3.1% |
|  | SARS-CoV-2 | 25.9% | 24.9% |
|  | RSV | 13.4% | 13.3% |
|  | hMPV | 5.6% | 5.1% |
|  | RVEV | 20.9% | 24.3% |
|  | ADV | 1.9% | 2.3% |
|  | PIV | 4.8% | 5.2% |
| **Death** | Influenza A | 25.7% | 21.8% |
|  | Influenza B | 2.3% | 1.7% |
|  | SARS-CoV-2 | 53.3% | 48.3% |
|  | RSV | 5.3% | 5.8% |
|  | hMPV | 2.9% | 3.0% |
|  | RVEV | 8.6% | 15.4% |
|  | ADV | 0.4% | 1.0% |
|  | PIV | 1.6% | 3.0% |

Supplementary Table 7. Proportional contribution to the incidence of each outcome by different viruses in each age group, before and after adjustment.

|  | **Age group** | **0-1** | | **2-4** | | **5-17** | | **18-64** | | **65-79** | | **80+** | |
| --- | --- | --- | --- | --- | --- | --- | --- | --- | --- | --- | --- | --- | --- |
| **Outcome** | **Virus** | **Unadj** | **Adj** | **Unadj** | **Adj** | **Unadj** | **Adj** | **Unadj** | **Adj** | **Unadj** | **Adj** | **Unadj** | **Adj** |
| **ED only** | Influenza A | 19.3% | 6.7% | 32.6% | 28.1% | 34.3% | 48.8% | 58.1% | 51.3% | 52.3% | 42.5% | 37.7% | 30.2% |
|  | Influenza B | 4.1% | 1.8% | 6.1% | 10.5% | 20.6% | 20.9% | 19.8% | 17.0% | 3.2% | 2.8% | 1.4% | 1.3% |
|  | SARS-CoV-2 | 11.0% | 2.9% | 2.0% | 0.8% | 9.6% | 1.9% | 21.5% | 20.9% | 43.2% | 42.6% | 56.5% | 51.5% |
|  | RSV | 33.0% | 38.9% | 16.3% | 26.2% | 4.1% | 1.1% | 0.5% | 1.3% | 1.4% | 2.1% | 4.2% | 4.3% |
|  | hMPV | 4.7% | 7.5% | 16.3% | 7.4% | 6.8% | 5.3% | 0.0% | 0.9% | 0.0% | 0.7% | 0.2% | 1.2% |
|  | RVEV | 15.8% | 30.5% | 14.3% | 22.7% | 16.4% | 18.9% | 0.1% | 7.9% | 0.0% | 8.7% | 0.0% | 10.7% |
|  | ADV | 5.1% | 3.9% | 8.2% | 2.0% | 1.4% | 0.3% | 0.0% | 0.3% | 0.0% | 0.1% | 0.0% | 0.1% |
|  | PIV | 6.9% | 7.9% | 4.1% | 2.1% | 6.8% | 2.8% | 0.0% | 0.4% | 0.0% | 0.5% | 0.0% | 0.8% |
| **Hospital admission** | Influenza A | 7.7% | 7.4% | 22.9% | 23.1% | 25.8% | 26.4% | 37.6% | 33.0% | 30.9% | 26.5% | 26.5% | 23.2% |
|  | Influenza B | 2.8% | 2.7% | 7.5% | 7.4% | 13.3% | 12.8% | 9.8% | 8.3% | 1.6% | 1.4% | 1.5% | 1.2% |
|  | SARS-CoV-2 | 5.1% | 5.5% | 2.5% | 3.1% | 6.7% | 7.6% | 31.2% | 30.7% | 50.7% | 47.7% | 63.3% | 59.4% |
|  | RSV | 40.6% | 39.5% | 18.2% | 18.0% | 6.3% | 5.9% | 4.9% | 5.6% | 5.5% | 5.4% | 4.6% | 5.9% |
|  | hMPV | 9.6% | 8.9% | 8.9% | 7.8% | 6.5% | 7.0% | 2.4% | 2.5% | 2.2% | 2.9% | 1.2% | 1.8% |
|  | RVEV | 26.2% | 27.5% | 29.1% | 29.8% | 34.4% | 32.8% | 11.3% | 16.1% | 6.9% | 12.9% | 2.5% | 7.1% |
|  | ADV | 2.5% | 2.6% | 2.7% | 3.1% | 2.9% | 3.1% | 1.0% | 1.4% | 0.3% | 0.5% | 0.2% | 0.3% |
|  | PIV | 5.5% | 5.8% | 8.3% | 7.6% | 4.1% | 4.6% | 1.9% | 2.5% | 1.7% | 2.5% | 0.2% | 1.1% |
| **ICU Admission** | Influenza A | 4.7% | 4.6% | 16.3% | 17.0% | 21.8% | 21.0% | 28.8% | 26.0% | 31.8% | 27.7% | 27.2% | 26.0% |
|  | Influenza B | 2.7% | 2.3% | 3.5% | 4.4% | 5.7% | 6.6% | 6.6% | 5.5% | 1.7% | 1.4% | 0.0% | 0.1% |
|  | SARS-CoV-2 | 4.6% | 5.5% | 0.0% | 1.0% | 6.6% | 6.2% | 29.2% | 27.1% | 35.1% | 33.5% | 47.9% | 44.6% |
|  | RSV | 40.5% | 39.0% | 10.6% | 12.0% | 2.8% | 3.1% | 7.3% | 7.7% | 7.2% | 7.1% | 6.6% | 6.8% |
|  | hMPV | 7.5% | 6.3% | 14.3% | 11.6% | 6.6% | 6.6% | 4.1% | 3.7% | 4.9% | 5.1% | 5.1% | 4.2% |
|  | RVEV | 32.3% | 33.8% | 32.0% | 32.5% | 42.4% | 41.7% | 18.2% | 23.2% | 14.7% | 19.9% | 10.2% | 12.9% |
|  | ADV | 3.2% | 3.1% | 3.5% | 4.4% | 3.8% | 4.5% | 2.0% | 2.7% | 0.0% | 0.8% | 2.0% | 2.0% |
|  | PIV | 4.5% | 5.4% | 19.7% | 17.1% | 10.3% | 10.2% | 3.9% | 4.1% | 4.5% | 4.6% | 1.0% | 3.3% |
| **Death** | Influenza A | 0.0% | 0.9% | 50.0% | 41.4% | 35.9% | 28.1% | 20.9% | 16.0% | 28.8% | 22.5% | 25.3% | 23.6% |
|  | Influenza B | 10.7% | 6.9% | 0.0% | 0.6% | 14.4% | 11.1% | 7.5% | 4.5% | 0.0% | 0.2% | 1.1% | 0.8% |
|  | SARS-CoV-2 | 10.7% | 6.6% | 0.0% | 0.0% | 14.2% | 16.1% | 29.9% | 25.6% | 52.1% | 48.4% | 64.2% | 60.5% |
|  | RSV | 0.0% | 3.8% | 0.0% | 1.0% | 7.1% | 5.9% | 10.4% | 12.0% | 5.2% | 4.9% | 4.1% | 4.2% |
|  | hMPV | 10.7% | 6.9% | 0.0% | 1.3% | 14.2% | 17.1% | 6.0% | 5.5% | 1.5% | 1.9% | 1.9% | 1.9% |
|  | RVEV | 57.3% | 65.2% | 50.0% | 51.4% | 7.1% | 15.5% | 19.4% | 27.5% | 10.3% | 18.0% | 3.0% | 7.2% |
|  | ADV | 10.7% | 6.8% | 0.0% | 2.1% | 0.0% | 0.5% | 0.0% | 1.2% | 0.0% | 0.8% | 0.4% | 0.7% |
|  | PIV | 0.0% | 3.0% | 0.0% | 2.3% | 7.1% | 5.8% | 6.0% | 7.5% | 2.2% | 3.4% | 0.0% | 1.1% |

#### Sensitivity analysis

For each sensitivity analysis table: the rows representing the default analysis are indicated by an asterisk in the second and/or third column; the columns indicate the number of hospital admissions from community infections confirmed (tested positive on day 0-2 after admission); those inferred from late testing (sum of the infection probabilities as inferred by the virus clearance model); those inferred among patients without a virological test within 6 days after admission (sum of the infection probabilities as inferred by the classification model); total inferred infections representing the sum of the confirmed infections and the two inferred components; adjusted totals, after accounting for patients with multiple inferred viruses; and the ratio between the adjusted total and the confirmed cases. Values in parentheses indicate 95% credibility intervals.

The first sensitivity analysis explored our assumptions around counting new admissions (Supplementary Table 8). Combining hospitalisations separated by less than 30 days moderately decreased admissions confirmed positive, with corresponding decrease in adjusted totals, but with slight increases in the adjustment ratio relative to these where these were considered separate hospital visits.

A second sensitivity analyses evaluated the effect of excluding co-detections at admission. Including co-detections increase the number of confirmed infections, particularly for RSV and RV/EV, but also consistently decreased the relative size of the subsequent adjustment, because adjustment was not applied to these infections as they were all by definition confirmed at admission (Supplementary Table 9).

In the third sensitivity analysis, alternative lengths of the admission and suspicion windows were evaluated (default 3 and 7 days, respectively). As expected, widening the admission window substantially increased the number of confirmed infections (Supplementary Table 10). For example, for influenza A the confirmed infections increased from 2651 with an admission window of 1 day to 4057 with 5 days. However, the inference from late testing compensated for this change, meaning that the differences in the final adjusted totals were much smaller (5071.1 and 4956.6 for 1 day and 5 days respectively), suggesting that the adjustment process compensated for true community infections that would otherwise have been excluded under more restrictive definitions. Extending the suspicion window from 7 to 10 days had a minor effect on the adjusted totals and adjustment ratio.

The final sensitivity analysis explored which data were included in the training and prediction analyses for untested patients (Supplementary Table 11). The alternative assumptions included the exclusion of virus-specific ICD-10 codes from the training and prediction steps, and the exclusion of later periods in patients’ stays from the training data. These alternative assumptions had little effect on inferred admissions attributed to influenza A and B, SARS-CoV-2, and RSV, but a modest effect on hMPV, ADV and PIV.

Supplementary Table 8. Sensitivity analysis of observed and inferred respiratory virus infections present at hospital admission under alternative readmission definitions.
In the primary analysis ("Separated"), any gap in the hospital stay of at least one day was considered a new admission. In the alternative analysis ("Combined"), admissions separated by fewer than 30 days of discharge were treated as a single admission.

| **Virus** | **Readmissions** | **Confirmed (positive day 0-2)** | **Inferred from late testing (tested day 3-6)** | **Inferred from untested (no test within 6 days)** | **Total inferred** | **Adjusted total** | **Ratio  adjusted/confirmed** |
| --- | --- | --- | --- | --- | --- | --- | --- |
| **InfluenzaA** | Separated* | 3865 | 305.0 (242.3, 314.3) | 860.9 (460.1, 1376.1) | 5030.8 (4567.5, 5555.4) | 4954.3 (4536.6, 5450.2) | 1.28 (1.17, 1.41) |
|  | Combined | 3756 | 289.5 (229.9, 298.2) | 793.8 (416.0, 1294.1) | 4839.3 (4401.9, 5348.4) | 4767.3 (4374.1, 5247.1) | 1.27 (1.16, 1.40) |
| **InfluenzaB** | Separated* | 904 | 96.6 (44.5, 106.4) | 199.1 (23.3, 471.7) | 1199.7 (971.7, 1482.1) | 1160.8 (965.8, 1422.3) | 1.28 (1.07, 1.57) |
|  | Combined | 876 | 93.6 (43.1, 102.8) | 191.0 (21.3, 453.8) | 1160.7 (940.5, 1432.6) | 1124.0 (934.9, 1375.4) | 1.28 (1.07, 1.57) |
| **SARS-CoV-2** | Separated* | 3972 | 312.7 (226.9, 320.2) | 1152.2 (995.1, 1349.9) | 5436.9 (5194.0, 5642.1) | 5401.1 (5174.0, 5586.2) | 1.36 (1.30, 1.41) |
|  | Combined | 3772 | 291.3 (212.1, 298.2) | 1059.0 (909.4, 1249.1) | 5122.3 (4893.5, 5319.3) | 5086.7 (4874.8, 5260.7) | 1.35 (1.29, 1.39) |
| **RSV** | Separated* | 2984 | 183.9 (134.9, 190.7) | 757.7 (387.5, 1496.7) | 3925.6 (3506.5, 4671.4) | 3772.5 (3447.6, 4376.0) | 1.26 (1.16, 1.47) |
|  | Combined | 2769 | 169.9 (124.0, 176.3) | 841.0 (412.7, 1618.5) | 3780.0 (3305.7, 4563.8) | 3606.0 (3239.7, 4239.0) | 1.30 (1.17, 1.53) |
| **hMPV** | Separated* | 625 | 64.3 (40.0, 70.3) | 229.6 (24.1, 947.9) | 918.9 (689.1, 1643.2) | 879.5 (681.4, 1486.3) | 1.41 (1.09, 2.38) |
|  | Combined | 567 | 60.2 (37.7, 65.7) | 232.1 (21.3, 958.3) | 859.3 (625.9, 1591.0) | 815.6 (618.3, 1421.1) | 1.44 (1.09, 2.51) |
| **RVEV** | Separated* | 1934 | 281.6 (226.3, 290.6) | 1935.2 (178.7, 8161.0) | 4150.8 (2339.1, 10385.6) | 3807.5 (2278.8, 9289.6) | 1.97 (1.18, 4.80) |
|  | Combined | 1757 | 259.1 (208.1, 267.4) | 1895.1 (178.1, 7806.0) | 3911.2 (2143.2, 9830.3) | 3575.0 (2085.5, 8771.2) | 2.03 (1.19, 4.99) |
| **ADV** | Separated* | 127 | 33.7 (13.9, 39.5) | 236.3 (3.5, 1105.1) | 397.0 (144.4, 1271.6) | 298.3 (140.2, 850.6) | 2.35 (1.10, 6.70) |
|  | Combined | 115 | 30.4 (12.7, 35.8) | 222.6 (3.5, 1059.4) | 368.0 (131.2, 1210.1) | 274.4 (127.0, 811.0) | 2.39 (1.10, 7.05) |
| **PIV** | Separated* | 266 | 49.5 (30.5, 54.4) | 419.1 (9.1, 1868.2) | 734.6 (305.7, 2188.6) | 600.5 (296.7, 1756.6) | 2.26 (1.12, 6.60) |
|  | Combined | 250 | 42.0 (25.8, 46.6) | 406.9 (8.6, 1773.9) | 699.0 (284.4, 2070.5) | 568.6 (275.6, 1659.5) | 2.27 (1.10, 6.64) |

Supplementary Table 9. Sensitivity analysis of observed and inferred respiratory virus infections present at hospital admission without and with patients with co-detection at admission.
In the primary analysis ("Excluded"), patients were excluded if they tested positive for more than one virus within days 0-2 since admission. In the alternative analysis ("Included"), these patients were included.

| **Virus** | **Co-detections** | **Confirmed (positive day 0-2)** | **Inferred from late testing (tested day 3-6)** | **Inferred from untested (no test within 6 days)** | **Total inferred** | **Adjusted total** | **Ratio  adjusted/confirmed** |
| --- | --- | --- | --- | --- | --- | --- | --- |
| **InfluenzaA** | Excluded* | 3865 | 305.0 (242.3, 314.3) | 860.9 (460.1, 1376.1) | 5030.8 (4567.5, 5555.4) | 4954.3 (4536.6, 5450.2) | 1.28 (1.17, 1.41) |
|  | Included | 3972 | 416.5 (353.8, 425.8) | 861.9 (460.3, 1377.1) | 5250.8 (4786.6, 5775.4) | 5061.8 (4644.1, 5557.7) | 1.27 (1.17, 1.40) |
| **InfluenzaB** | Excluded* | 904 | 96.6 (44.5, 106.4) | 199.1 (23.3, 471.7) | 1199.7 (971.7, 1482.1) | 1160.8 (965.8, 1422.3) | 1.28 (1.07, 1.57) |
|  | Included | 919 | 113.0 (60.8, 122.7) | 199.1 (23.3, 471.7) | 1230.7 (1002.7, 1513.1) | 1175.5 (980.4, 1437.0) | 1.28 (1.07, 1.56) |
| **SARS-CoV-2** | Excluded* | 3972 | 312.7 (226.9, 320.2) | 1152.2 (995.1, 1349.9) | 5436.9 (5194.0, 5642.1) | 5401.1 (5174.0, 5586.2) | 1.36 (1.30, 1.41) |
|  | Included | 4071 | 419.7 (333.8, 427.1) | 1152.2 (995.1, 1351.3) | 5643.0 (5400.0, 5849.4) | 5500.2 (5273.1, 5685.3) | 1.35 (1.30, 1.40) |
| **RSV** | Excluded* | 2984 | 183.9 (134.9, 190.7) | 757.7 (387.5, 1496.7) | 3925.6 (3506.5, 4671.4) | 3772.5 (3447.6, 4376.0) | 1.26 (1.16, 1.47) |
|  | Included | 3331 | 558.3 (509.3, 565.1) | 758.5 (387.6, 1498.5) | 4647.4 (4227.5, 5394.2) | 4119.1 (3794.2, 4722.7) | 1.24 (1.14, 1.42) |
| **hMPV** | Excluded* | 625 | 64.3 (40.0, 70.3) | 229.6 (24.1, 947.9) | 918.9 (689.1, 1643.2) | 879.5 (681.4, 1486.3) | 1.41 (1.09, 2.38) |
|  | Included | 709 | 161.3 (136.9, 167.3) | 229.6 (24.1, 948.2) | 1100.0 (870.1, 1824.6) | 963.6 (765.5, 1570.4) | 1.36 (1.08, 2.21) |
| **RVEV** | Excluded* | 1934 | 281.6 (226.3, 290.6) | 1935.2 (178.7, 8161.0) | 4150.8 (2339.1, 10385.6) | 3807.5 (2278.8, 9289.6) | 1.97 (1.18, 4.80) |
|  | Included | 2320 | 698.8 (643.5, 707.8) | 1937.8 (178.9, 8173.3) | 4956.5 (3142.3, 11200.9) | 4193.3 (2664.7, 9675.5) | 1.81 (1.15, 4.17) |
| **ADV** | Excluded* | 127 | 33.7 (13.9, 39.5) | 236.3 (3.5, 1105.1) | 397.0 (144.4, 1271.6) | 298.3 (140.2, 850.6) | 2.35 (1.10, 6.70) |
|  | Included | 255 | 189.0 (169.3, 194.8) | 239.6 (3.5, 1122.4) | 683.3 (427.5, 1571.9) | 426.0 (267.9, 978.3) | 1.67 (1.05, 3.84) |
| **PIV** | Excluded* | 266 | 49.5 (30.5, 54.4) | 419.1 (9.1, 1868.2) | 734.6 (305.7, 2188.6) | 600.5 (296.7, 1756.6) | 2.26 (1.12, 6.60) |
|  | Included | 330 | 120.0 (101.0, 124.9) | 427.8 (9.2, 1897.0) | 877.3 (439.8, 2351.4) | 664.0 (360.2, 1820.1) | 2.02 (1.09, 5.52) |

Supplementary Table 10. Sensitivity analysis of observed and inferred respiratory virus infections present at hospital admission under alternative admission and suspicion windows.
For each virus, the analysis was repeated under different lengths of the admission window and the suspicion window.

| **Virus** | **Admission window (days p.a.)** | **Suspicion window (days p.a.)** | **Confirmed (positive day 0-2)** | **Inferred from late testing (tested day 3-6)** | **Inferred from untested (no test within 6 days)** | **Total inferred** | **Adjusted total** | **Ratio  adjusted/confirmed** |
| --- | --- | --- | --- | --- | --- | --- | --- | --- |
| **Influenza A** | 1 | 7 | 2651 | 1716.0 (1291.5, 1763.5) | 860.9 (460.1, 1376.1) | 5227.9 (4402.6, 5790.6) | 5071.7 (4316.0, 5605.3) | 1.91 (1.63, 2.11) |
|  | 2 | 7 | 3659 | 536.4 (427.0, 553.7) | 860.9 (460.1, 1376.1) | 5056.2 (4546.1, 5588.8) | 4969.9 (4507.7, 5474.0) | 1.36 (1.23, 1.50) |
|  | 3* | 7* | 3865 | 305.6 (237.9, 318.0) | 860.9 (460.1, 1376.1) | 5031.4 (4563.0, 5559.2) | 4954.9 (4532.4, 5453.7) | 1.28 (1.17, 1.41) |
|  | 4 | 7 | 3977 | 184.0 (142.8, 193.0) | 860.9 (460.1, 1376.1) | 5021.9 (4580.0, 5546.2) | 4950.9 (4553.6, 5445.9) | 1.24 (1.14, 1.37) |
|  | 5 | 7 | 4057 | 104.3 (83.5, 108.6) | 860.9 (460.1, 1376.1) | 5022.2 (4600.7, 5541.8) | 4956.6 (4577.4, 5447.1) | 1.22 (1.13, 1.34) |
|  | 1 | 10 | 2651 | 1832.1 (1388.3, 1886.3) | 773.6 (398.0, 1275.0) | 5256.7 (4437.3, 5812.3) | 5095.7 (4346.4, 5622.3) | 1.92 (1.64, 2.12) |
|  | 2 | 10 | 3659 | 642.5 (496.3, 669.6) | 773.6 (398.0, 1275.0) | 5075.1 (4553.3, 5603.6) | 4984.4 (4512.1, 5484.5) | 1.36 (1.23, 1.50) |
|  | 3 | 10 | 3865 | 416.2 (326.5, 430.8) | 773.6 (398.0, 1275.0) | 5054.8 (4589.5, 5570.8) | 4974.0 (4555.3, 5461.6) | 1.29 (1.18, 1.41) |
|  | 4 | 10 | 3977 | 296.9 (229.9, 310.5) | 773.6 (398.0, 1275.0) | 5047.5 (4604.9, 5562.5) | 4973.0 (4575.7, 5459.0) | 1.25 (1.15, 1.37) |
|  | 5 | 10 | 4057 | 216.1 (169.7, 226.0) | 773.6 (398.0, 1275.0) | 5046.7 (4624.7, 5558.0) | 4977.4 (4598.6, 5460.0) | 1.23 (1.13, 1.35) |
| **Influenza B** | 1 | 7 | 593 | 480.2 (237.8, 513.5) | 199.1 (23.3, 471.7) | 1272.3 (854.0, 1578.2) | 1211.7 (836.4, 1496.0) | 2.04 (1.41, 2.52) |
|  | 2 | 7 | 858 | 153.5 (66.9, 165.5) | 199.1 (23.3, 471.7) | 1210.5 (948.1, 1495.2) | 1169.3 (941.0, 1433.0) | 1.36 (1.10, 1.67) |
|  | 3* | 7* | 904 | 96.2 (41.6, 105.8) | 199.1 (23.3, 471.7) | 1199.3 (968.9, 1481.5) | 1160.4 (963.1, 1421.7) | 1.28 (1.07, 1.57) |
|  | 4 | 7 | 940 | 59.0 (28.4, 63.8) | 199.1 (23.3, 471.7) | 1198.1 (991.6, 1475.5) | 1160.8 (986.5, 1417.5) | 1.23 (1.05, 1.51) |
|  | 5 | 7 | 959 | 37.9 (16.3, 41.6) | 199.1 (23.3, 471.7) | 1195.9 (998.5, 1472.3) | 1160.9 (994.7, 1416.5) | 1.21 (1.04, 1.48) |
|  | 1 | 10 | 593 | 490.7 (239.3, 533.1) | 187.6 (20.4, 449.7) | 1271.3 (852.7, 1575.8) | 1211.0 (835.9, 1494.0) | 2.04 (1.41, 2.52) |
|  | 2 | 10 | 858 | 178.9 (82.1, 194.4) | 187.6 (20.4, 449.7) | 1224.5 (960.5, 1502.1) | 1181.9 (952.2, 1438.7) | 1.38 (1.11, 1.68) |
|  | 3 | 10 | 904 | 119.0 (56.9, 131.0) | 187.6 (20.4, 449.7) | 1210.7 (981.3, 1484.7) | 1170.6 (974.2, 1424.0) | 1.29 (1.08, 1.58) |
|  | 4 | 10 | 940 | 80.9 (38.1, 89.4) | 187.6 (20.4, 449.7) | 1208.6 (998.5, 1479.1) | 1170.3 (992.6, 1420.2) | 1.25 (1.06, 1.51) |
|  | 5 | 10 | 959 | 59.5 (26.3, 68.4) | 187.6 (20.4, 449.7) | 1206.1 (1005.7, 1477.1) | 1170.0 (1001.1, 1420.4) | 1.22 (1.04, 1.48) |
| **SARS-CoV-2** | 1 | 7 | 3110 | 1309.6 (888.1, 1344.7) | 1152.2 (995.1, 1350.1) | 5571.8 (4993.2, 5804.8) | 5481.7 (4944.4, 5697.8) | 1.76 (1.59, 1.83) |
|  | 2 | 7 | 3867 | 426.6 (300.4, 437.0) | 1152.2 (995.1, 1349.9) | 5445.8 (5162.5, 5654.0) | 5406.1 (5140.2, 5594.3) | 1.40 (1.33, 1.45) |
|  | 3* | 7* | 3972 | 312.7 (226.5, 319.7) | 1152.2 (995.1, 1349.9) | 5436.9 (5193.6, 5641.7) | 5401.0 (5173.6, 5585.8) | 1.36 (1.30, 1.41) |
|  | 4 | 7 | 4060 | 224.1 (167.0, 229.9) | 1152.2 (995.1, 1349.9) | 5436.3 (5222.1, 5639.9) | 5404.1 (5204.3, 5587.6) | 1.33 (1.28, 1.38) |
|  | 5 | 7 | 4153 | 150.0 (114.7, 152.7) | 1152.2 (995.1, 1349.9) | 5455.2 (5262.7, 5655.7) | 5426.6 (5247.3, 5607.2) | 1.31 (1.26, 1.35) |
|  | 1 | 10 | 3110 | 1436.3 (955.3, 1469.1) | 1034.8 (887.8, 1222.4) | 5581.1 (4953.1, 5801.5) | 5482.9 (4900.1, 5686.7) | 1.76 (1.58, 1.83) |
|  | 2 | 10 | 3867 | 547.4 (387.1, 562.4) | 1034.8 (887.8, 1222.2) | 5449.2 (5142.0, 5651.6) | 5403.7 (5115.6, 5585.8) | 1.40 (1.32, 1.44) |
|  | 3 | 10 | 3972 | 434.3 (315.7, 445.6) | 1034.8 (887.8, 1222.2) | 5441.1 (5175.6, 5639.8) | 5399.5 (5151.5, 5578.0) | 1.36 (1.30, 1.40) |
|  | 4 | 10 | 4060 | 348.9 (258.9, 356.7) | 1034.8 (887.8, 1222.2) | 5443.6 (5206.7, 5638.9) | 5405.9 (5185.1, 5581.0) | 1.33 (1.28, 1.37) |
|  | 5 | 10 | 4153 | 272.7 (208.6, 278.5) | 1034.8 (887.8, 1222.2) | 5460.4 (5249.4, 5653.7) | 5426.7 (5230.1, 5599.8) | 1.31 (1.26, 1.35) |
| **RSV** | 1 | 7 | 1927 | 1586.3 (1296.2, 1643.4) | 758.5 (387.6, 1498.2) | 4271.8 (3610.8, 5068.5) | 3885.4 (3343.7, 4567.8) | 2.02 (1.74, 2.37) |
|  | 2 | 7 | 2846 | 360.8 (282.2, 371.3) | 757.7 (387.5, 1496.7) | 3964.5 (3515.8, 4713.9) | 3785.4 (3432.6, 4396.0) | 1.33 (1.21, 1.54) |
|  | 3* | 7* | 2984 | 183.9 (135.4, 191.9) | 757.7 (387.5, 1496.7) | 3925.6 (3507.0, 4672.6) | 3772.6 (3448.0, 4377.1) | 1.26 (1.16, 1.47) |
|  | 4 | 7 | 3049 | 105.9 (76.9, 111.1) | 757.7 (387.5, 1496.7) | 3912.6 (3513.5, 4656.8) | 3769.6 (3462.4, 4367.9) | 1.24 (1.14, 1.43) |
|  | 5 | 7 | 3085 | 56.8 (38.4, 60.7) | 757.7 (387.5, 1496.7) | 3899.5 (3511.0, 4642.4) | 3764.5 (3466.5, 4360.5) | 1.22 (1.12, 1.41) |
|  | 1 | 10 | 1927 | 1637.1 (1344.1, 1709.3) | 723.4 (367.9, 1455.3) | 4287.5 (3639.0, 5091.6) | 3897.5 (3366.5, 4585.2) | 2.02 (1.75, 2.38) |
|  | 2 | 10 | 2846 | 408.9 (320.2, 427.5) | 722.6 (367.8, 1453.8) | 3977.5 (3534.0, 4727.3) | 3794.1 (3446.2, 4404.1) | 1.33 (1.21, 1.55) |
|  | 3 | 10 | 2984 | 235.9 (173.2, 246.2) | 722.6 (367.8, 1453.8) | 3942.5 (3525.0, 4684.0) | 3784.8 (3461.4, 4383.5) | 1.27 (1.16, 1.47) |
|  | 4 | 10 | 3049 | 152.8 (105.8, 161.4) | 722.6 (367.8, 1453.8) | 3924.4 (3522.6, 4664.2) | 3777.6 (3468.1, 4371.1) | 1.24 (1.14, 1.43) |
|  | 5 | 10 | 3085 | 105.2 (73.6, 111.1) | 722.6 (367.8, 1453.8) | 3912.8 (3526.4, 4649.9) | 3773.7 (3477.7, 4363.7) | 1.22 (1.13, 1.41) |
| **hMPV** | 1 | 7 | 350 | 455.4 (299.7, 492.1) | 229.6 (24.1, 948.0) | 1035.0 (673.8, 1790.1) | 931.1 (619.3, 1593.4) | 2.66 (1.77, 4.55) |
|  | 2 | 7 | 583 | 116.3 (70.0, 124.5) | 229.6 (24.1, 947.9) | 928.9 (677.2, 1655.4) | 883.4 (665.3, 1496.9) | 1.52 (1.14, 2.57) |
|  | 3* | 7* | 625 | 64.4 (35.9, 75.8) | 229.6 (24.1, 947.9) | 919.0 (685.1, 1648.7) | 879.6 (677.9, 1491.2) | 1.41 (1.08, 2.39) |
|  | 4 | 7 | 645 | 38.9 (25.7, 43.6) | 229.6 (24.1, 947.9) | 913.5 (694.9, 1636.5) | 876.3 (689.0, 1479.5) | 1.36 (1.07, 2.29) |
|  | 5 | 7 | 657 | 18.5 (11.5, 23.0) | 229.6 (24.1, 947.9) | 905.1 (692.7, 1627.9) | 870.4 (688.7, 1472.3) | 1.32 (1.05, 2.24) |
|  | 1 | 10 | 350 | 474.8 (307.9, 513.7) | 220.3 (21.1, 934.1) | 1045.1 (679.1, 1797.8) | 939.3 (623.7, 1599.2) | 2.68 (1.78, 4.57) |
|  | 2 | 10 | 583 | 145.1 (93.7, 159.3) | 220.3 (21.1, 934.0) | 948.4 (697.8, 1676.3) | 899.8 (683.7, 1514.5) | 1.54 (1.17, 2.60) |
|  | 3 | 10 | 625 | 84.4 (53.6, 94.2) | 220.3 (21.1, 934.0) | 929.7 (699.7, 1653.2) | 888.0 (690.5, 1494.0) | 1.42 (1.10, 2.39) |
|  | 4 | 10 | 645 | 53.6 (29.7, 66.0) | 220.3 (21.1, 934.0) | 918.8 (695.8, 1645.0) | 880.1 (689.4, 1485.9) | 1.36 (1.07, 2.30) |
|  | 5 | 10 | 657 | 35.5 (20.1, 43.9) | 220.3 (21.1, 934.0) | 912.8 (698.3, 1634.9) | 876.3 (693.2, 1477.5) | 1.33 (1.06, 2.25) |
| **RVEV** | 1 | 7 | 1154 | 1407.8 (1117.8, 1469.3) | 1936.9 (178.9, 8165.7) | 4498.7 (2450.7, 10789.0) | 3984.6 (2214.2, 9703.3) | 3.45 (1.92, 8.41) |
|  | 2 | 7 | 1786 | 470.8 (381.8, 485.8) | 1935.3 (178.7, 8161.6) | 4192.1 (2346.5, 10433.4) | 3828.9 (2264.5, 9340.1) | 2.14 (1.27, 5.23) |
|  | 3* | 7* | 1934 | 280.1 (223.4, 289.3) | 1935.2 (178.7, 8161.0) | 4149.3 (2336.2, 10384.2) | 3806.3 (2276.2, 9288.6) | 1.97 (1.18, 4.80) |
|  | 4 | 7 | 2015 | 179.5 (142.7, 187.1) | 1935.2 (178.7, 8161.0) | 4129.7 (2336.5, 10363.0) | 3794.4 (2284.4, 9263.4) | 1.88 (1.13, 4.60) |
|  | 5 | 7 | 2080 | 96.3 (76.2, 99.8) | 1935.2 (178.7, 8160.9) | 4111.5 (2334.9, 10340.7) | 3785.3 (2292.2, 9239.6) | 1.82 (1.10, 4.44) |
|  | 1 | 10 | 1154 | 1494.1 (1193.4, 1559.8) | 1884.7 (166.1, 8074.9) | 4532.8 (2513.6, 10788.7) | 4010.0 (2267.4, 9693.5) | 3.47 (1.96, 8.40) |
|  | 2 | 10 | 1786 | 549.3 (444.9, 568.5) | 1883.1 (166.0, 8070.8) | 4218.4 (2397.0, 10425.3) | 3848.8 (2307.8, 9324.8) | 2.15 (1.29, 5.22) |
|  | 3 | 10 | 1934 | 356.5 (285.7, 370.7) | 1883.0 (166.0, 8070.2) | 4173.6 (2385.7, 10374.9) | 3824.8 (2319.0, 9272.6) | 1.98 (1.20, 4.79) |
|  | 4 | 10 | 2015 | 254.4 (201.1, 265.0) | 1883.0 (166.0, 8070.1) | 4152.4 (2382.1, 10350.1) | 3811.9 (2324.1, 9245.0) | 1.89 (1.15, 4.59) |
|  | 5 | 10 | 2080 | 170.8 (135.8, 178.3) | 1883.0 (166.0, 8070.1) | 4133.9 (2381.8, 10328.4) | 3802.7 (2333.0, 9221.8) | 1.83 (1.12, 4.43) |
| **ADV** | 1 | 7 | 64 | 209.9 (108.0, 230.4) | 237.3 (3.5, 1111.3) | 511.2 (175.5, 1405.7) | 371.9 (136.2, 1036.4) | 5.81 (2.13, 16.19) |
|  | 2 | 7 | 110 | 70.5 (35.2, 77.1) | 236.5 (3.5, 1106.5) | 417.0 (148.7, 1293.6) | 311.4 (138.3, 876.8) | 2.83 (1.26, 7.97) |
|  | 3* | 7* | 127 | 32.2 (16.3, 38.3) | 236.3 (3.5, 1105.1) | 395.4 (146.8, 1270.4) | 297.8 (142.0, 850.1) | 2.35 (1.12, 6.69) |
|  | 4 | 7 | 135 | 20.4 (7.8, 23.8) | 236.3 (3.5, 1105.1) | 391.7 (146.3, 1263.9) | 295.2 (142.9, 840.0) | 2.19 (1.06, 6.22) |
|  | 5 | 7 | 138 | 11.4 (4.4, 13.2) | 235.7 (3.5, 1103.4) | 385.1 (145.9, 1254.6) | 292.4 (144.1, 831.1) | 2.12 (1.04, 6.02) |
|  | 1 | 10 | 64 | 217.1 (95.7, 243.5) | 235.4 (3.5, 1106.4) | 516.4 (163.1, 1413.8) | 374.3 (127.0, 1041.9) | 5.85 (1.98, 16.28) |
|  | 2 | 10 | 110 | 75.2 (36.1, 82.4) | 234.6 (3.5, 1101.6) | 419.8 (149.6, 1294.0) | 312.9 (139.1, 875.8) | 2.84 (1.26, 7.96) |
|  | 3 | 10 | 127 | 39.8 (20.6, 47.6) | 234.3 (3.5, 1100.2) | 401.2 (151.0, 1274.8) | 301.8 (145.2, 852.6) | 2.38 (1.14, 6.71) |
|  | 4 | 10 | 135 | 26.5 (11.6, 31.5) | 234.3 (3.5, 1100.2) | 395.8 (150.1, 1266.7) | 298.2 (145.9, 841.4) | 2.21 (1.08, 6.23) |
|  | 5 | 10 | 138 | 17.5 (7.6, 20.7) | 233.7 (3.5, 1098.5) | 389.3 (149.1, 1257.2) | 295.1 (146.6, 832.3) | 2.14 (1.06, 6.03) |
| **PIV** | 1 | 7 | 157 | 208.3 (119.7, 225.4) | 421.5 (9.2, 1879.2) | 786.7 (285.9, 2261.6) | 646.7 (260.7, 1894.3) | 4.12 (1.66, 12.07) |
|  | 2 | 7 | 250 | 73.2 (40.4, 79.5) | 419.6 (9.1, 1869.8) | 742.7 (299.5, 2199.4) | 608.7 (290.2, 1776.6) | 2.43 (1.16, 7.11) |
|  | 3* | 7* | 266 | 49.2 (30.0, 54.8) | 419.1 (9.1, 1868.2) | 734.4 (305.1, 2189.0) | 600.5 (296.3, 1757.2) | 2.26 (1.11, 6.61) |
|  | 4 | 7 | 275 | 33.9 (18.5, 36.7) | 419.1 (9.1, 1868.2) | 728.0 (302.6, 2179.9) | 594.1 (295.4, 1743.3) | 2.16 (1.07, 6.34) |
|  | 5 | 7 | 282 | 22.0 (12.7, 23.8) | 418.9 (9.1, 1867.1) | 722.9 (303.9, 2172.9) | 591.2 (298.1, 1736.4) | 2.10 (1.06, 6.16) |
|  | 1 | 10 | 157 | 222.7 (134.2, 246.8) | 411.3 (8.3, 1865.0) | 790.9 (299.6, 2268.8) | 650.7 (272.2, 1900.0) | 4.14 (1.73, 12.10) |
|  | 2 | 10 | 250 | 87.2 (52.5, 96.6) | 409.4 (8.3, 1855.6) | 746.5 (310.9, 2202.3) | 612.2 (299.7, 1778.4) | 2.45 (1.20, 7.11) |
|  | 3 | 10 | 266 | 61.2 (37.8, 67.3) | 408.9 (8.3, 1854.0) | 736.2 (312.1, 2187.3) | 602.3 (302.1, 1755.1) | 2.26 (1.14, 6.60) |
|  | 4 | 10 | 275 | 47.4 (29.3, 52.3) | 408.9 (8.3, 1854.0) | 731.4 (312.6, 2181.3) | 597.6 (304.2, 1744.3) | 2.17 (1.11, 6.34) |
|  | 5 | 10 | 282 | 34.1 (20.9, 37.3) | 408.7 (8.3, 1852.9) | 724.8 (311.2, 2172.3) | 593.4 (304.4, 1735.5) | 2.10 (1.08, 6.15) |

Supplementary Table 11. Sensitivity analysis of observed and inferred respiratory virus infections present at hospital admission under alternative criteria for data inclusion in machine learning classification datasets to predict test results of untested individuals.
In the primary analysis ("All included"), all periods of patients’ stays and all ICD-10 codes were susceptible to be included in the training datasets, but only periods of patients’ stays which began within 3 days of admission were used for prediction. In an alternative analysis (“Only admissions data”), only periods of patients’ stays which began within 3 days of admission were used for training AND prediction. In a second alternative (“No virus-specific codes”), ICD-10 codes which name specific pathogens were not included in either training or prediction.

| **Virus** | **Data inclusion** | **Confirmed (positive day 0-2)** | **Inferred from late testing (tested day 3-6)** | **Inferred from untested (no test within 6 days)** | **Total inferred** | **Adjusted total** | **Ratio  adjusted/confirmed** |
| --- | --- | --- | --- | --- | --- | --- | --- |
| InfluenzaA | All* | 3865 | 305.0 (242.3, 314.3) | 860.9 (460.1, 1376.1) | 5030.8 (4567.5, 5555.4) | 4954.3 (4536.6, 5450.2) | 1.28 (1.17, 1.41) |
|  | No virus-specific codes | 3865 | 305.0 (242.3, 314.3) | 956.1 (167.5, 2544.2) | 5126.1 (4274.9, 6723.4) | 5018.5 (4249.5, 6528.2) | 1.30 (1.10, 1.69) |
|  | Only admissions data | 3865 | 305.0 (242.3, 314.3) | 856.1 (471.6, 1351.1) | 5026.0 (4578.9, 5530.4) | 4949.3 (4544.3, 5425.3) | 1.28 (1.18, 1.40) |
| InfluenzaB | All* | 904 | 96.6 (44.5, 106.4) | 199.1 (23.3, 471.7) | 1199.7 (971.7, 1482.1) | 1160.8 (965.8, 1422.3) | 1.28 (1.07, 1.57) |
|  | No virus-specific codes | 904 | 96.6 (44.5, 106.4) | 238.7 (17.8, 861.3) | 1239.3 (966.3, 1871.7) | 1193.0 (956.7, 1791.2) | 1.32 (1.06, 1.98) |
|  | Only admissions data | 904 | 96.6 (44.5, 106.4) | 158.0 (13.6, 456.0) | 1158.6 (962.1, 1466.4) | 1126.7 (957.3, 1409.6) | 1.25 (1.06, 1.56) |
| SARS-CoV-2 | All* | 3972 | 312.7 (226.9, 320.2) | 1152.2 (995.1, 1349.9) | 5436.9 (5194.0, 5642.1) | 5401.1 (5174.0, 5586.2) | 1.36 (1.30, 1.41) |
|  | No virus-specific codes | 3972 | 312.7 (226.9, 320.2) | 1329.7 (624.9, 2574.0) | 5614.4 (4823.8, 6866.2) | 5453.2 (4772.4, 6520.3) | 1.37 (1.20, 1.64) |
|  | Only admissions data | 3972 | 312.7 (226.9, 320.2) | 1158.0 (993.8, 1359.8) | 5442.7 (5192.7, 5651.9) | 5396.5 (5165.4, 5579.9) | 1.36 (1.30, 1.40) |
| RSV | All* | 2984 | 183.9 (134.9, 190.7) | 757.7 (387.5, 1496.7) | 3925.6 (3506.5, 4671.4) | 3772.5 (3447.6, 4376.0) | 1.26 (1.16, 1.47) |
|  | No virus-specific codes | 2984 | 183.9 (134.9, 190.7) | 866.7 (258.8, 2500.2) | 4034.6 (3377.7, 5674.9) | 3800.3 (3313.9, 5025.1) | 1.27 (1.11, 1.68) |
|  | Only admissions data | 2984 | 183.9 (134.9, 190.7) | 759.8 (368.1, 1528.4) | 3927.7 (3487.0, 4703.2) | 3752.7 (3421.8, 4378.4) | 1.26 (1.15, 1.47) |
| hMPV | All* | 625 | 64.3 (40.0, 70.3) | 229.6 (24.1, 947.9) | 918.9 (689.1, 1643.2) | 879.5 (681.4, 1486.3) | 1.41 (1.09, 2.38) |
|  | No virus-specific codes | 625 | 64.3 (40.0, 70.3) | 307.7 (2.2, 1596.7) | 997.0 (667.2, 2292.0) | 907.9 (660.7, 1862.0) | 1.45 (1.06, 2.98) |
|  | Only admissions data | 625 | 64.3 (40.0, 70.3) | 185.3 (22.8, 830.0) | 874.7 (687.7, 1525.4) | 832.5 (679.7, 1373.6) | 1.33 (1.09, 2.20) |
| RVEV | All* | 1934 | 281.6 (226.3, 290.6) | 1935.2 (178.7, 8161.0) | 4150.8 (2339.1, 10385.6) | 3807.5 (2278.8, 9289.6) | 1.97 (1.18, 4.80) |
|  | No virus-specific codes | 1934 | 281.6 (226.3, 290.6) | 2423.7 (145.3, 10521.3) | 4639.4 (2305.6, 12745.9) | 4039.9 (2233.8, 10758.0) | 2.09 (1.15, 5.56) |
|  | Only admissions data | 1934 | 281.6 (226.3, 290.6) | 1909.9 (190.0, 7477.3) | 4125.5 (2350.3, 9701.8) | 3690.1 (2276.3, 8552.4) | 1.91 (1.18, 4.42) |
| ADV | All* | 127 | 33.7 (13.9, 39.5) | 236.3 (3.5, 1105.1) | 397.0 (144.4, 1271.6) | 298.3 (140.2, 850.6) | 2.35 (1.10, 6.70) |
|  | No virus-specific codes | 127 | 33.7 (13.9, 39.5) | 267.9 (2.0, 1292.4) | 428.6 (142.9, 1458.9) | 304.0 (138.2, 943.1) | 2.39 (1.09, 7.43) |
|  | Only admissions data | 127 | 33.7 (13.9, 39.5) | 299.7 (3.7, 1198.5) | 460.4 (144.6, 1364.9) | 318.5 (140.2, 902.1) | 2.51 (1.10, 7.10) |
| PIV | All* | 266 | 49.5 (30.5, 54.4) | 419.1 (9.1, 1868.2) | 734.6 (305.7, 2188.6) | 600.5 (296.7, 1756.6) | 2.26 (1.12, 6.60) |
|  | No virus-specific codes | 266 | 49.5 (30.5, 54.4) | 457.9 (4.1, 2271.2) | 773.4 (300.6, 2591.6) | 621.7 (293.2, 2023.8) | 2.34 (1.10, 7.61) |
|  | Only admissions data | 266 | 49.5 (30.5, 54.4) | 597.6 (9.7, 2373.9) | 913.0 (306.2, 2694.3) | 676.2 (297.0, 1994.3) | 2.54 (1.12, 7.50) |
